# Forecasting neuroradiology demand from radiological reports: a retrospective time-series analysis

**DOI:** 10.64898/2026.12.22.26371277

**Authors:** Mohammad J. Ahmed, Henry Watkins, Mohamad Zeina, Joseph Hansen-Shearer, Tarek Yousry, Rolf Jäger, Parashkev Nachev, James K. Ruffle

**Affiliations:** Queen Square Institute of Neurology, University College London, London, UK; Fujitsu Research of Europe, UK; National Hospital for Neurology and Neurosurgery, University College London Hospitals NHS Foundation Trust, London, UK

**Author notes:** Correspondence to: Dr James K Ruffle, Address: Queen Square Institute of Neurology, UCL, London WC1N 3BG, UK.

**Keywords:** Neuroradiology, demand forecasting, natural-language processing, time series, workforce planning

## Abstract

**Background:** Operational planning of imaging services typically relies on the number of sessions, without differentiating by findings. In neuroradiology, we quantified changes in imaging volume by pathology domain, tested whether pathology domains improved forecasts of total volume, and evaluated whether forecasting each pathology separately was more accurate than forecasting total workload apportioned by recent case mix.

**Methods:** A validated natural-language processing pipeline labelled 212,806 MRI head studies at our tertiary neuroscience centre (2000–2018) with any of sixteen pathology domains. We forecast total studies from one model fitted to the total (pathology-unaware) or from summed forecasts for each domain (pathology-aware). We compared eight models over a final 24 months withheld from fitting with composites that forecast total domain assignments once with Prophet and divided them between domains by recent shares (pathology-aware) or equally (pathology-unaware).

**Findings:** Between 2002 and 2018, all sixteen domains grew by 10.6–20.0% per year (all Benjamini–Hochberg-adjusted P < 0.0001). A median of 77.8% of each domain’s growth came from more studies overall. Share of domain assignments rose in seven and fell in four, by a relative 1.5– 4.4% per year (all adjusted P ≤ 0.0013). Pathology-aware forecasts of total studies were more accurate in 13 of 35 comparisons, with no significant difference after adjustment. For forecasts of each domain, no fitted model was more accurate than the pathology-aware composite on average (mean root mean squared error 17.37 against 18.12 for Prophet, the most accurate; difference −0.75, 95% CI −2.39 to 0.70), whereas the pathology-unaware composite was far less accurate (109.67).

**Interpretation:** Pathology domain quantification did not consistently improve forecasts of how much imaging our centre would undertake overall but was essential for forecasting what it would consist of. Services could plan subspecialty workload from one forecast of total activity, apportioned by recent report-derived case mix.

**Research in context:** *Evidence before this study:* We searched PubMed from database inception to Nov 27, 2026, without language restrictions. We included studies that forecast imaging demand, described trends in neuroimaging workload, or used natural-language processing of radiology reports to follow findings over time. Six searches combined terms for imaging (“radiology”, “medical imaging”, “magnetic resonance”, “computed tomography”, “neuroradiology”), activity (“demand”, “workload”, “examination volume”, “utilisation”) and method (“forecast”, “time series”, “natural language processing”, “radiology report”, “hierarchical forecast”, “top-down”, “TabPFN”). We also searched OpenAlex and articles citing the main forecasting studies. Of 408 PubMed records, 37 met inclusion criteria (n = 18 forecast imaging demand, n = 16 described neuroimaging trends, n = 3 used report text). Earlier studies forecast total examinations by modality, subspecialty, or department, and a few planning models estimated demand from patient numbers by diagnosis or indication. Neuroimaging studies report rising use. Natural-language processing of reports has been used to predict individual patients’ later radiology use and to compare findings between periods. However, we found no study that had forecast imaging demand by pathology taken from reports, compared pathology-level forecasts with a forecast of total volume divided by case mix, or applied tabular foundation models to health-service demand. The forecasting studies were mostly retrospective and from one or two centres, and we did not formally assess their risk of bias.

*Added value of this study:* We labelled 212,806 MRI head studies performed at a large UK tertiary neuroscience centre between 2000 and 2018 across sixteen pathology domains using a validated natural-language processing pipeline. Between 2002 and 2018, every domain grew by 10.6–20.0% per year, though most of that growth reflected rising total neuroimaging activity. Nonetheless, the share of all domain assignments rose in seven domains and fell in four, although every domain grew in number. Forecasts of total studies were not consistently more accurate when summed from pathology-level forecasts than when fitted to the total. We compared eight forecasting models fitted to each domain with a pathology-aware composite that forecast total volume once and divided it between domains by their recent shares. Over a final 24 months withheld from fitting, the composite had a lower mean error than each of the eight models, although its difference from Prophet, the most accurate of them, was not statistically significant. The composite again had the lowest mean error averaged over five starting points between 2008 and 2016. A pathology-unaware composite, which divided the same forecast equally between domains, was far less accurate. These data illustrated how demand has changed across pathology domains in one service, and that forecasting each pathology separately did not, on average, improve on a single forecast of the total.

*Implications of all the available evidence:* Demand for medical imaging continues to outpace available resources. Earlier work suggests clinical services should plan from forecasts rather than respond as demand arrives. Taken with earlier evidence that clinical demand can be forecast, our findings suggest that pathology-aware planning in neuroradiology can be reasonably achieved using a single forecast of total workload, divided by recent case mix. This was on average at least as accurate as models fitted to each pathology, and classical time-series methods were at least as accurate as a recent machine-learning model in most domains. Report-derived pathology data could therefore be used to 1) anticipate clinical imaging demand in health services, and 2) quantify how the mix of pathologies being imaged changes over time. Such practice may help inform staffing, scanner capacity and subspecialty training. These approaches should be evaluated prospectively across other hospitals, imaging modalities, and healthcare systems.

## Introduction

Healthcare practice has evolved substantially over the last 20 years, with a marked increase in demand for medical imaging, including diagnostic neuroimaging^1^. Research covering 1990 to 2021 shows a growing global burden of neurological disease, with disability-adjusted life-years rising by 18.2% even though age-standardised rates fell by 27.0%, a rise that has been observed to align with population growth and ageing and with greater exposure to environmental, metabolic and lifestyle risks^2^. In England, between April 2024 and March 2025, 49.9 million imaging tests were performed in the National Health Service (NHS), 5.9% more than the 47.2 million reported in the 12 months prior, with a 10.1% increase in the total number of magnetic resonance imaging (MRI) scans^3^. This increase in demand continues to strain NHS services^1^, with 396,182 patients in England on the waiting list for an MRI scan at the end of June 2026, a growth of 18.3% from June 2025, and 22.3% of patients waiting six weeks or more^4^. As waiting times for diagnostic services increase, diagnosis and treatment are delayed^5,6^. Imaging delays are also associated with longer hospital stays and higher healthcare costs^7^, while reporting shortfalls escalate costs, including from outsourcing to manage excess demand^6^.

Previous literature suggests that radiology departments should plan ahead using forecasts rather than responding as demand arrives^8^. However, much clinical information in radiology resides in its free-text reports, which lack a standard structure and have hitherto been difficult to analyse at the scale and detail that rigorous time-series forecasting requires^9,10^. Many studies have therefore investigated natural-language processing (NLP) approaches to extract these data^9^, with generally high reported performance^10,11^. Report text has been used to predict individual patients’ later use of radiology^12^, and imaging demand has been estimated from patient numbers by indication^13^. However, to our knowledge, no studies have used radiological report-derived pathology domains to forecast imaging demand for operational service planning.

Using a large single-institution corpus of 212,806 MRI head studies over a 19-year window at University College London Hospitals NHS Foundation Trust, we leveraged the previously published Neuradicon study^11^, which used NLP to convert unstructured clinical reports into structured data. By counting the pathology domains assigned to each report by month, we provided an overview of neuroradiology demand that could be reviewed and modelled statistically. We then used these longitudinal data to evaluate eight forecasting models and assess their ability to forecast service requirements. We aimed to test whether pathology domains improved forecasts of total volume, and whether forecasting each pathology separately was more accurate than forecasting total volume and apportioning it by recent case mix. We found that demand grew across all sixteen pathology domains, and although pathology workloads differed widely, this growth largely reflected rising overall volume rather than a shift in case mix. Pathology domains did not consistently improve forecasts of total volume but were needed to forecast what that volume consisted of. Forecasting each pathology separately offered no advantage, on average, over one forecast of total volume shared between pathologies by their recent case mix, whereas the same forecast shared equally between pathologies was far less accurate. Neuroradiology services could therefore reasonably be planned from a forecast of total activity apportioned by report-derived case mix.

## Methods

### Data source and cohort

This study analysed a later, larger export of the previously curated Neuradicon dataset, whose pipeline used named-entity recognition to extract clinically relevant terms and their negation from free-text reports and categorised the terms by pathology domain (Fig. 1)^11^. The dataset comprised 384,172 studies from 207,587 distinct patients over the full period of the export (February 1999 to February 2023). After excluding seven undated studies and those dated outside 1 January 2000 to 31 December 2018 (see below), the analysed cohort comprised 212,806 studies from 121,380 patients (Supplementary Fig. S1). The data export was restricted to MRI head studies. This study is reported according to the RECORD statement.

**Figure 1.**
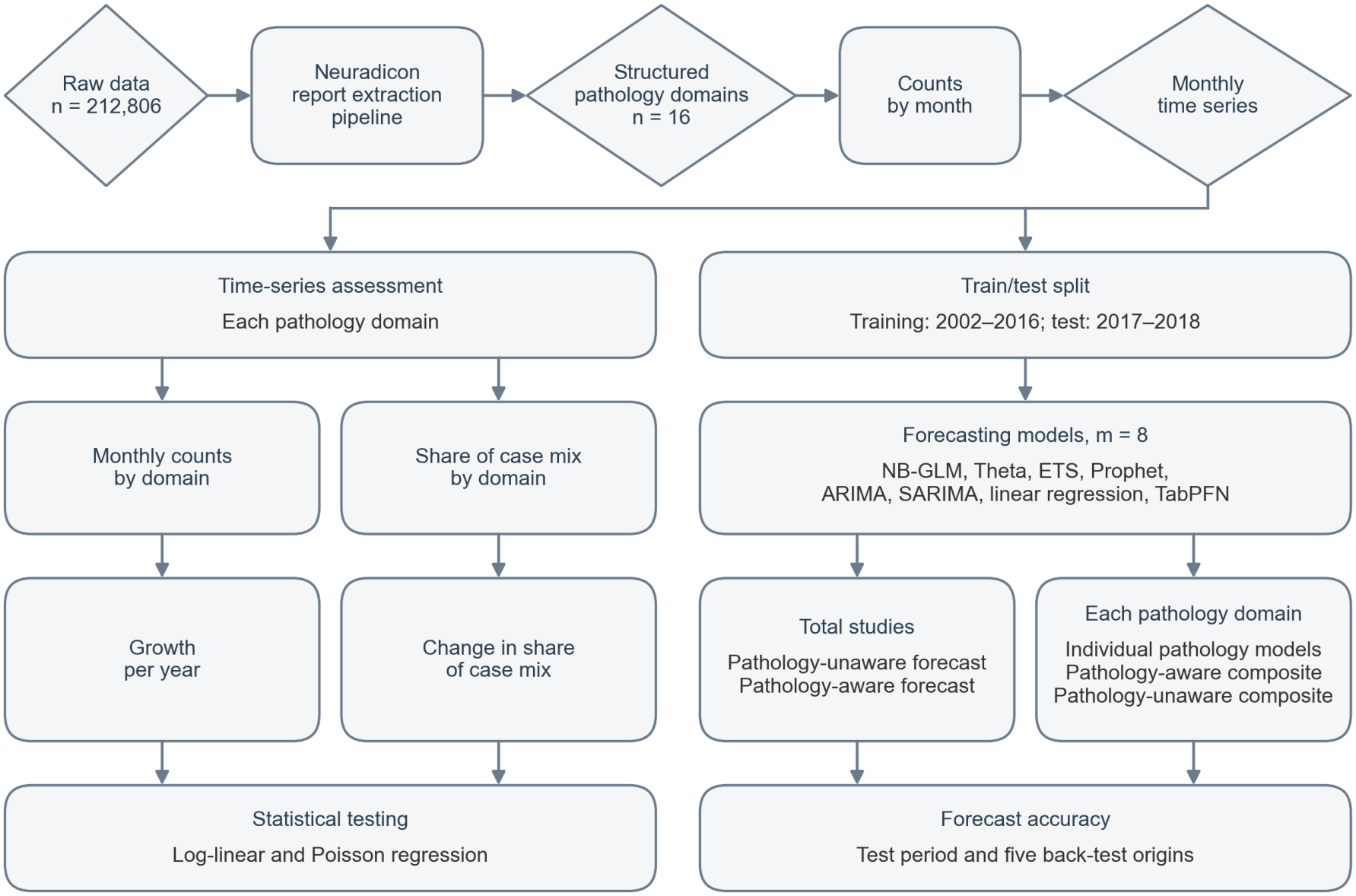
Study design and analytical pipeline. Free-text neuroradiology MRI reports were processed through the previously developed and validated Neuradicon pipeline^11^ to yield indicators across sixteen pathology domains. We then counted these by month. From the monthly time series, we assessed each domain’s counts and share of case mix and tested its growth and change in share. For forecasting, data were split into a model training period (January 2002 to December 2016, 180 months) and a held-out test period (January 2017 to December 2018, 24 months). Eight models forecast total studies, either fitted to the total (pathology-unaware) or summed from their forecasts for each domain and for studies naming none, with each study counted once (pathology-aware). We fitted the same models to each pathology domain and compared them with two composite benchmarks (total domain assignments forecast once and divided between domains by their shares over the preceding 24 months, pathology-aware, or equally, pathology-unaware). We assessed accuracy over the test period and in a back-test from five forecast origins. Abbreviations: ARIMA, autoregressive integrated moving average; ETS, exponential smoothing; m, number of models; MRI, magnetic resonance imaging; NB-GLM, negative binomial generalised linear model; SARIMA, seasonal autoregressive integrated moving average; TabPFN, Tabular Prior-data Fitted Network; Theta, Theta method.

### Ethics

This project was conducted at University College London Hospitals NHS Foundation Trust as a service evaluation and optimisation project using irrevocably anonymised data (service evaluation reference 34-202627-SE), which did not require research ethics approval because its primary objective was service improvement rather than research^11^. No patient-identifiable data ever left the NHS environment.

### Pathology domains and monthly series

The previously published and validated Neuradicon software labelled each report with any of sixteen pathology domains, as follows: Cerebrovascular, Congenital/Developmental, Cerebrospinal Fluid (CSF) Disorders, Endocrine, Haemorrhagic, Infectious, Inflammatory/Autoimmune, Ischaemic, Metabolic/Nutritional/Toxic, Musculoskeletal, Neoplastic/Paraneoplastic, Neurodegenerative/Dementia, Ophthalmological, Post-Treatment, Traumatic, and Vascular, or with none of them. We counted each asserted (non-negated) domain only once per report, regardless of how many times it was mentioned (Fig. 2). For example, ‘no evidence of acute infarction’ is negated, whereas ‘mild small vessel disease’ asserts ischaemic pathology. The unit of analysis was the imaging study, meaning that patients scanned more than once for the same underlying condition contributed separate counts for each visit. This was because we forecast study volume rather than disease incidence. Each study had a single report (i.e. counts of studies and of reports were the same). To assess whether changes in reporting style over the study period could have affected these domain assignments, we qualitatively reviewed 500 randomly selected reports from across the study period (Supplementary Methods). We then formed a monthly series for each domain across the 19-year analysis window. The pipeline also assigned each report a class (normal, normal for age, comparative or abnormal). We defined a normal study as one classed as normal or normal for age in which no pathology domain was asserted.

**Figure 2.**
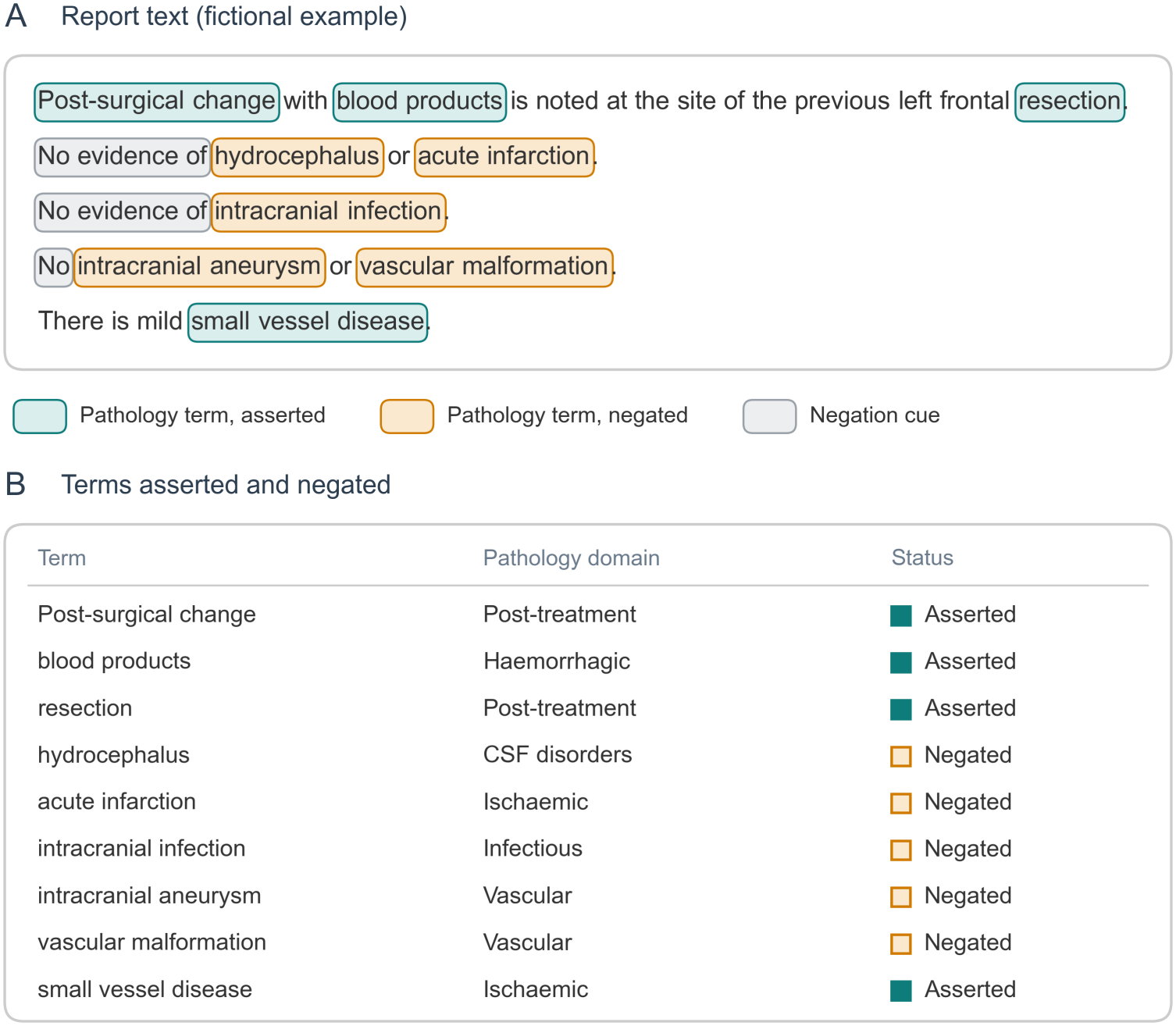
Worked example of report labelling. (A) A fictional report, with the pathology terms and negation cues the pipeline identifies. (B) Each term with its pathology domain and whether it is asserted or negated. A domain is labelled present for a report when at least one of its terms is asserted and counted once per report. Here, post-treatment, haemorrhagic and ischaemic pathology are present; ischaemic pathology is present although acute infarction is negated, because small vessel disease is asserted. Abbreviation: CSF, cerebrospinal fluid.

We estimated growth in each pathology domain between January 2002 and December 2018 by fitting an ordinary least-squares line to the logarithm of the monthly counts plus one (some months had no reports) against time, with Newey–West standard errors (maximum lag 12 months). This assumed a constant percentage growth rate, so each estimate was an average over the period. P values were adjusted for testing sixteen domains by the false discovery rate (Benjamini–Hochberg method).

To separate growth in total activity from change in case mix, we fitted the same model to total monthly assignments and to total monthly studies. The three slopes split each domain’s growth exactly into growth in studies, growth in the number of domains named per study, and change in the domain’s share of assignments, each given as a percentage of the domain’s growth. A Poisson regression of the domain’s count on time, with the logarithm of total assignments as offset and Newey–West standard errors, gave the change in the domain’s share, with its 95% confidence interval (CI) and a Benjamini–Hochberg-adjusted P value. We treated the split as descriptive and the change in share as the main statistical estimate. As a sensitivity analysis, we re-estimated growth by Poisson regression and the change in share by log-linear regression (Supplementary Results).

Two factors, both beyond our control, influenced the choice of the 2000–2018 study period. Firstly, the hospital’s electronic patient record system changed in late March 2019, causing a break in the source export unrelated to demand. Secondly, from 2020, the COVID-19 pandemic abruptly changed radiology activity beyond anything a reasonable forecast could predict^14^. We therefore closed the study window on 31 December 2018.

### Forecasting protocol

All models were trained and evaluated under a single study protocol on the 204 months from January 2002 to December 2018. We excluded the first 24 months of the study window from modelling for two data-quality reasons (Supplementary Methods).

We divided the data into a training period from January 2002 to December 2016 (180 months) and a held-out test period from January 2017 to December 2018 (24 months). Each model was fitted once on the training period and then forecast the following 24 months. No test-period observations entered the fitting or scaling steps. We repeated the comparison from five starting points, or forecast origins (December 2008, 2010, 2012, 2014 and 2016), refitting the models to all data up to each origin, reselecting their settings and forecasting the next 24 months (the back-test; Supplementary Methods).

We compared eight forecasting models: linear regression^15^, Holt–Winters exponential smoothing^16,17^, the Theta method^18^, a negative binomial generalised linear model, autoregressive integrated moving average (ARIMA)^19^, seasonal ARIMA, Prophet^20^ and TabPFN-3 (Tabular Prior-data Fitted Network)^21^. We modelled each pathology domain independently, with no information shared between domains. We also forecast total monthly studies, counting each study once regardless of whether it named a pathology. We did so with two approaches: 1) by fitting a model to the total (pathology-unaware), and 2) by summing the same model’s forecasts for each pathology domain, with a study naming several domains divided equally between them, and for studies naming none (pathology-aware; Supplementary Methods). The full specifications are given in the Supplementary Material (Supplementary Methods and Supplementary Table S1).

### Statistical analysis

We evaluated the forecast accuracy on the held-out test period using the coefficient of determination (R²), mean absolute error (MAE), root mean squared error (RMSE) and mean absolute percentage error (MAPE). We selected the model with the lowest RMSE over the test period for each domain. Although MAPE has no units, it is inflated in domains with small counts. We therefore did not use it to rank models across domains^22^.

Diebold–Mariano tests^23^ compared each pair of models within each domain on squared error, with errors pooled across the five origins of the back-test (Supplementary Methods). Benjamini–Hochberg control was applied across all 448 tests (28 pairs of models in each of sixteen domains). To compare models across domains, we ranked them by RMSE within each domain and used a Friedman test^24^ to assess whether their average ranks differed by more than chance. Since a radiological report could carry several pathology domains, the Friedman test could overstate statistical significance. We therefore compared each pair of models’ mean ranks using a two-way cluster bootstrap (100,000 resamples), which resamples whole domains and runs of consecutive months together. We compared model performance over the test period against two naïve benchmarks (seasonal naïve and drift forecasts; Supplementary Methods). Unless otherwise stated, all tests were two-sided, with significance assessed at α = 0.05, after Benjamini–Hochberg multiple comparison adjustment where stated.

Lastly, we constructed a pathology-aware composite benchmark (hereafter referred to as the composite) in which we forecast total monthly volume (the sum of assignments across the sixteen domains) once and divided it among domains according to each domain’s share of all assignments over the final 24 months of the training period. As a necessary baseline to establish whether pathology-domain information helped operational forecasting at all, we also constructed a pathology-unaware composite, which divided the same total forecast equally among the sixteen domains and used no pathology-domain information. We forecast total volume with Prophet, the model with the lowest mean test-period RMSE. We evaluated the composite at each back-test origin and assessed its test-period mean RMSE difference from each fitted model using the two-way cluster bootstrap (1,000,000 resamples), with two-sided P values from the same resamples. We compared the two composites in the same way. We also tested whether the composite was non-inferior to the individually fitted Prophet models, at a margin of 5% of their mean RMSE, chosen after the main comparison (one-sided α = 0.025).

## Results

### Dataset characteristics

Across 212,806 MRI head studies, 123,229 (57.9%) documented at least one pathology. A further 89,577 (42.1%) studies had no asserted pathology domain, and 40,057 (18.8%) were labelled as normal. We identified 204,989 pathology-domain assignments across 228 monthly time points from January 2000 to December 2018. Ischaemic pathology was the largest domain (n = 41,451; 20.2%), followed by post-treatment pathology (n = 32,022; 15.6%; Table 1, Fig. 3). Studies per patient per calendar year rose from 1.06 in 2000 to 1.50 in 2018, and domains named per study with any pathology rose from 1.43 to 1.74 (Supplementary Results). A qualitative review of 500 randomly selected reports found no material change in reporting style over time.

**Figure 3.**
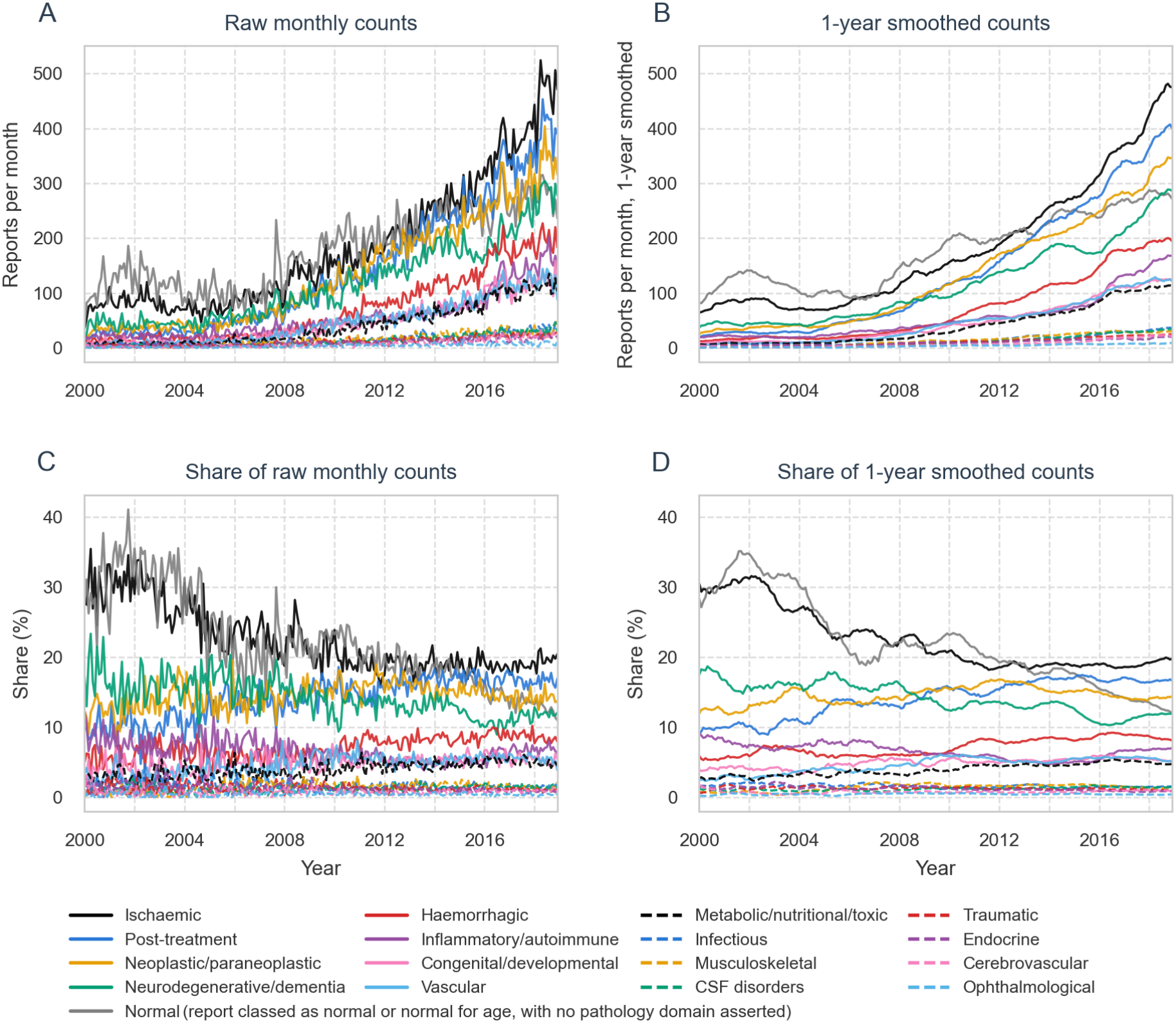
Temporal trends of pathology domains over the study period. (A) Raw monthly counts per domain. (B) 1-year smoothed counts. (C) Percentage share of raw monthly counts. (D) Percentage share of the 1-year smoothed counts. Smoothed counts are centred 12-month moving averages, and the shares of the sixteen domains are of all domain assignments. Solid lines show the eight largest pathology domains and dashed lines the eight smallest. The solid grey line shows normal studies (classed as normal or normal for age, with no pathology domain asserted). Abbreviations: CSF, cerebrospinal fluid.

**Table 1.** Distribution of pathology domains across the full study period, and their growth and change in share from 2002 to 2018. The split gives the percentages of the domain’s growth that came from growth in studies, from more domains named per study and from change in its share (a negative value means that part reduced growth). Adjusted P: Benjamini–Hochberg-adjusted P value for growth and for the change in share. Abbreviations: CI, confidence interval; CSF, cerebrospinal fluid.

| **Pathology Domain** | **Total (n)** | **% of all assignments** | **Growth per year, % (95% CI)** | **Fold change** | **Growth from studies / domains per study / share (%)** | **Adjusted P (growth)** | **Change in share per year, % (95% CI)** | **Adjusted P (share)** |
|---|---|---|---|---|---|---|---|---|
| Ischaemic | 41,451 | 20.2% | 12.8 (11.2–14.5) | 7.7 | 99.2 / 23.4 / −22.6 | <0.0001 | −2.0 (−2.9 to −1.2) | <0.0001 |
| Post-Treatment | 32,022 | 15.6% | 19.7 (18.4–20.9) | 20.8 | 66.8 / 15.8 / 17.4 | <0.0001 | 2.3 (1.6 to 3.1) | <0.0001 |
| Neoplastic / Paraneoplastic | 30,260 | 14.8% | 16.3 (15.0–17.7) | 13.0 | 79.1 / 18.7 / 2.2 | <0.0001 | −0.2 (−0.8 to 0.4) | 0.56 |
| Neurodegenerative / Dementia | 26,265 | 12.8% | 12.9 (11.8–13.9) | 7.7 | 99.1 / 23.4 / −22.5 | <0.0001 | −2.6 (−3.3 to −1.9) | <0.0001 |
| Haemorrhagic | 16,181 | 7.9% | 18.6 (16.6–20.8) | 18.0 | 70.1 / 16.6 / 13.3 | <0.0001 | 2.6 (1.6 to 3.6) | <0.0001 |
| Inflammatory / Autoimmune | 12,627 | 6.2% | 13.8 (12.3–15.2) | 8.9 | 92.8 / 21.9 / −14.8 | <0.0001 | −0.6 (−2.1 to 1.0) | 0.53 |
| Congenital / Developmental | 10,690 | 5.2% | 18.1 (16.5–19.8) | 16.8 | 71.9 / 17.0 / 11.1 | <0.0001 | 1.5 (0.7 to 2.4) | 0.00041 |
| Vascular | 10,525 | 5.1% | 19.6 (18.3–20.9) | 20.7 | 66.8 / 15.8 / 17.4 | <0.0001 | 2.1 (0.9 to 3.3) | 0.0013 |
| Metabolic / Nutritional / Toxic | 9,129 | 4.5% | 20.0 (18.8–21.3) | 21.9 | 65.7 / 15.5 / 18.8 | <0.0001 | 3.3 (2.3 to 4.3) | <0.0001 |
| Infectious | 3,095 | 1.5% | 13.5 (11.9–15.1) | 8.5 | 94.9 / 22.4 / −17.3 | <0.0001 | −1.0 (−2.0 to 0.0) | 0.061 |
| Musculoskeletal | 3,087 | 1.5% | 19.0 (15.3–22.8) | 19.0 | 68.9 / 16.3 / 14.8 | <0.0001 | 0.4 (−2.3 to 3.2) | 0.77 |
| CSF Disorders | 2,676 | 1.3% | 18.0 (16.1–19.9) | 16.4 | 72.5 / 17.1 / 10.4 | <0.0001 | 3.1 (2.0 to 4.2) | <0.0001 |
| Traumatic | 2,409 | 1.2% | 13.2 (12.2–14.2) | 8.1 | 96.8 / 22.9 / −19.7 | <0.0001 | −2.0 (−2.8 to −1.2) | <0.0001 |
| Endocrine | 2,115 | 1.0% | 10.6 (8.9–12.5) | 5.5 | 118.5 / 28.0 / −46.5 | <0.0001 | −4.4 (−5.6 to −3.1) | <0.0001 |
| Cerebrovascular | 1,617 | 0.8% | 17.0 (15.5–18.4) | 14.2 | 76.4 / 18.0 / 5.6 | <0.0001 | 3.7 (2.3 to 5.1) | <0.0001 |
| Ophthalmological | 840 | 0.4% | 11.7 (10.2–13.3) | 6.5 | 107.9 / 25.5 / −33.4 | <0.0001 | −1.7 (−3.4 to 0.1) | 0.082 |
| Total | 204,989 | 100% | 16.0 (14.8–17.1) | 12.3 | – | – | – | – |

All sixteen pathology domains grew significantly between January 2002 and December 2018, by a median of 16.7% per year (range 10.6% to 20.0%; Table 1, Fig. 4A). Poisson regression gave similar rates (10.7% to 19.7% per year; Supplementary Results). Total monthly assignments grew by 16.0% per year (95% CI 14.8% to 17.1%) and studies by 12.7% per year (95% CI 11.6% to 13.9%). Normal studies grew more slowly, by 7.4% per year (95% CI 5.8% to 9.1%), and fell from 29.7% of studies in 2000 to 12.6% in 2018 (Figs. 3 and 4A). Across domains, a median of 77.8% of each domain’s growth came from growth in studies, 18.4% from more domains named per study and 3.9% from change in its share (Table 1; Supplementary Results).

**Figure 4.**
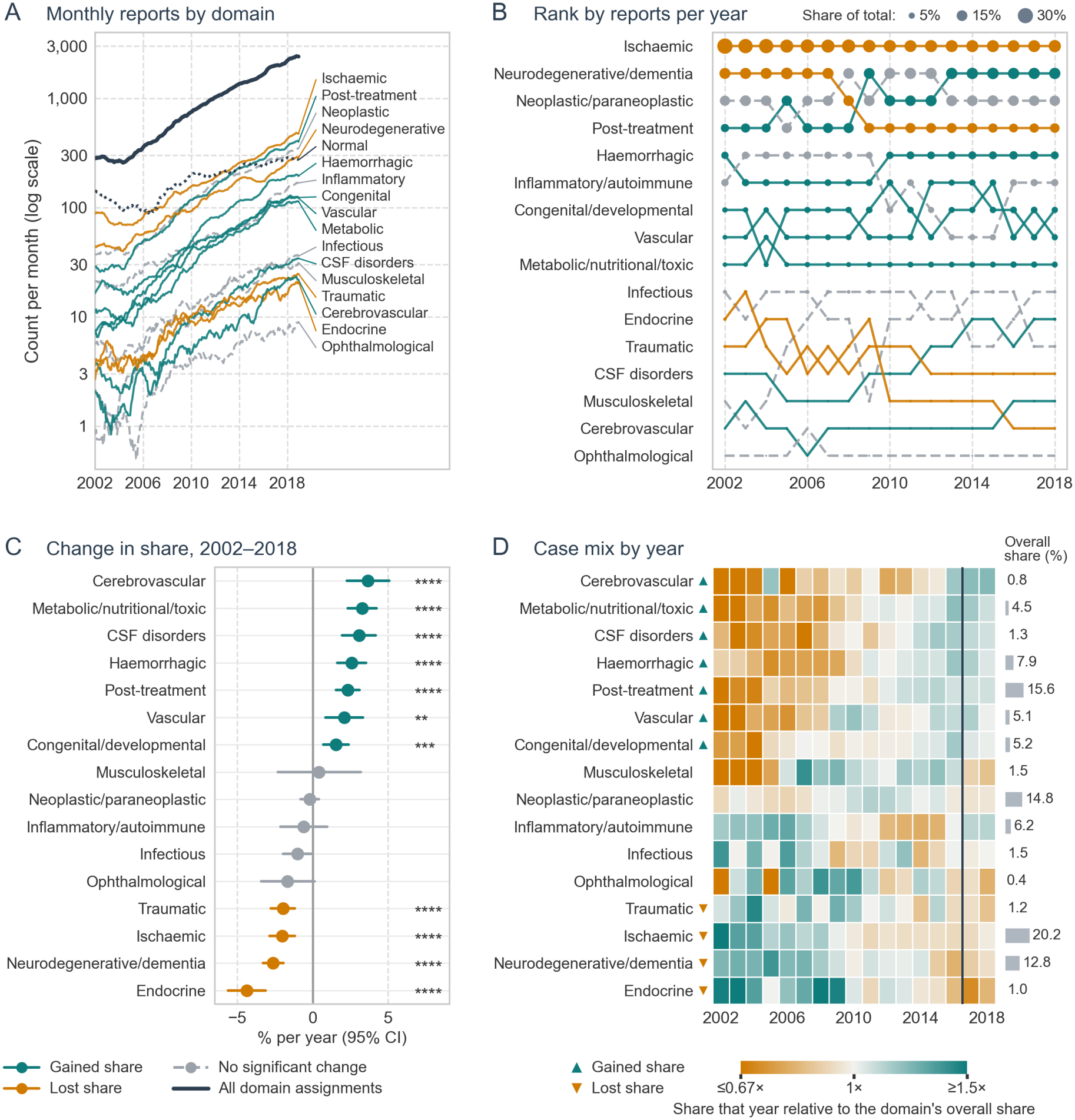
Growth and case mix by pathology domain. (A) Monthly report count for each domain, named at the end of its line and coloured by whether its share of all domain assignments significantly increased (teal), decreased (orange) or did not significantly differ (grey, dashed), their sum across domains (dark) and normal studies (dark, dotted), with centred 12-month moving averages on a logarithmic y-axis. (B) Rank of each domain by its reports in each year, with lines coloured and dashed as in A. Point size is proportional to the domain’s share that year. Domains are named in their order in 2002, with the largest at the top. (C) Relative change per year in each domain’s share of all domain assignments from a Poisson regression with the logarithm of all domain assignments as offset (circles, with 95% confidence intervals; colours as in A); positive values indicate a rising share. Asterisks give the Benjamini–Hochberg-adjusted P value of Table 1: * P < 0.05, ** P < 0.01, *** P < 0.001, **** P < 0.0001. (D) Each domain’s share of all domain assignments in each year, relative to its share across the full study period. Domains are in the order of panel C. Bars give each domain’s share over the full study period (per Table 1). Cells are teal where the share is above the full-period share and orange where it is below. Triangles mark the domains whose share rose or fell significantly, and the vertical line marks the start of the forecasting test period. Abbreviations: CI, confidence interval; CSF, cerebrospinal fluid.

Despite this, case mix still varied between 2002 and 2018 (Fig. 4C), with the share of total assignments changing significantly in eleven of the sixteen pathology domains (Table 1). Seven domains gained share by 1.5% to 3.7% per year (all Benjamini–Hochberg-adjusted P ≤ 0.0013); from largest to smallest, these were cerebrovascular, metabolic/nutritional/toxic, CSF disorders, haemorrhagic, post-treatment, vascular, and congenital/developmental. Four lost share by 2.0% to 4.4% per year (all adjusted P < 0.0001), although their counts still grew; from largest loss to smallest, these were endocrine, neurodegenerative/dementia, ischaemic, and traumatic. The shares of ophthalmological, infectious, inflammatory/autoimmune, neoplastic/paraneoplastic and musculoskeletal pathology did not change significantly. Ischaemic pathology was the largest domain in every year. Although its share of assignments fell from 30.7% in 2002 to 19.7% in 2018, its count grew by 12.8% per year (Table 1). Post-treatment pathology rose from 9.1% to 16.6% over the same period, and from the fourth-largest domain to the second (Fig. 4B and D).

### Forecasting total volume

For forecasting total monthly studies (mean 2,087 per month over the test period), the negative binomial model was the most accurate of the eight models fitted to the total (RMSE 153.4; MAPE 5.7%; Supplementary Table S2). Summing a model’s forecasts for each pathology domain and for studies naming none (pathology-aware) did not consistently improve on fitting the model to the total (pathology-unaware). Averaged over the five forecast origins, Prophet’s RMSE was 128.4 for pathology-aware forecasts and 119.7 for pathology-unaware forecasts (Supplementary Fig. S2). Across the seven models whose two forecasts differed, the pathology-aware forecast was more accurate in 13 of 35 comparisons of a model at an origin, but the pathology-aware and pathology-unaware forecasts did not differ significantly by the Diebold–Mariano test (all adjusted P ≥ 0.15). Over months 25 to 60 of forecasts made 60 months ahead from three origins, the pathology-aware forecast was more accurate in 7 of 21 comparisons (Supplementary Results).

### Forecasting model performance

Percentage error followed domain size, with the best model’s MAPE ranging from 6.7% to 8.7% in the four largest domains, 7.9% to 11.6% in the next five, and 14.2% to 47.5% in the seven smallest (Table 1 and Supplementary Table S3). The best model explained between none and about half of the variation in monthly counts over the test period (best-model R² −0.01 to 0.53), and R² was negative for most other models (Supplementary Table S3). Six of the eight model architectures achieved the lowest RMSE in at least one domain. Prophet led in six domains. Observed and forecast series for all sixteen domains are shown in Figs. 5 and 6. Prophet achieved the lowest mean RMSE of the fitted models (18.12; range across domains 3.46 to 48.82) and the best mean rank (Table 2). For the best model in each domain, the width of the RMSE’s 95% CI averaged 50% of the RMSE (Supplementary Methods).

**Figure 5.**
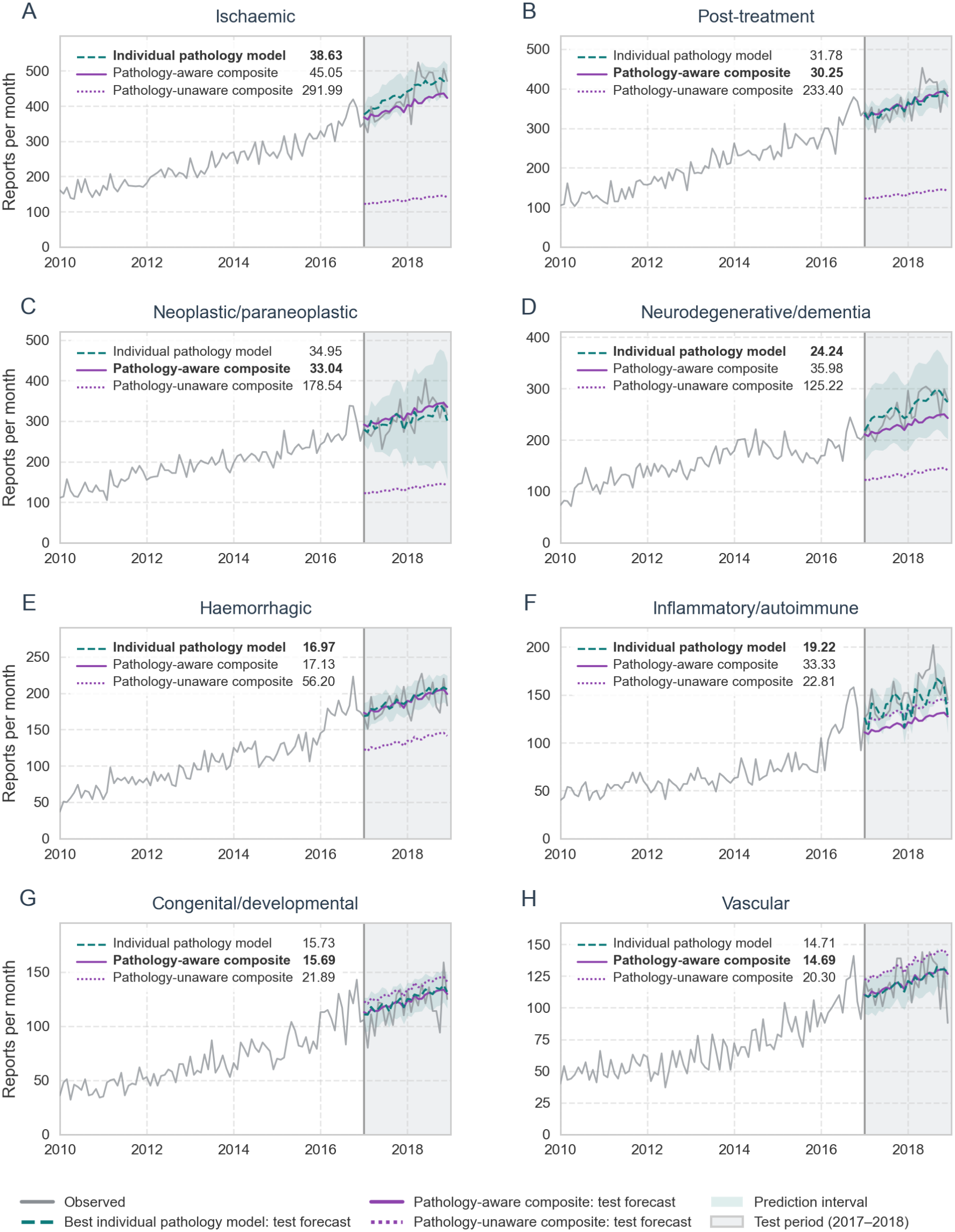
Monthly report counts, the best-performing individual pathology model and the pathology-aware and pathology-unaware composites for the eight largest pathology domains. Observed monthly counts are grey. Panels show January 2010 onwards, so the test period is easier to read (models were trained from January 2002). Each panel shows the test-period forecast of the individual pathology model with the lowest test-period RMSE in that domain (Table 2: A, TabPFN; B, Prophet; C, seasonal ARIMA; D, negative binomial; E, Prophet; F, exponential smoothing; G, Prophet; H, Prophet; dashed teal, with the nominal 95% prediction interval shaded). The solid purple line is the test-period forecast of the pathology-aware composite, and the dotted purple line that of the pathology-unaware composite, which is the same in every panel. The box in each panel gives the test-period RMSE of the three forecasts, with the lowest in bold. N.B. For TabPFN (panel A), the shading is not a prediction interval; rather, it shows the 5th–95th percentiles of the simulated paths (Supplementary Methods). Abbreviations: ARIMA, autoregressive integrated moving average; RMSE, root mean squared error; TabPFN, Tabular Prior-data Fitted Network.

**Figure 6.**
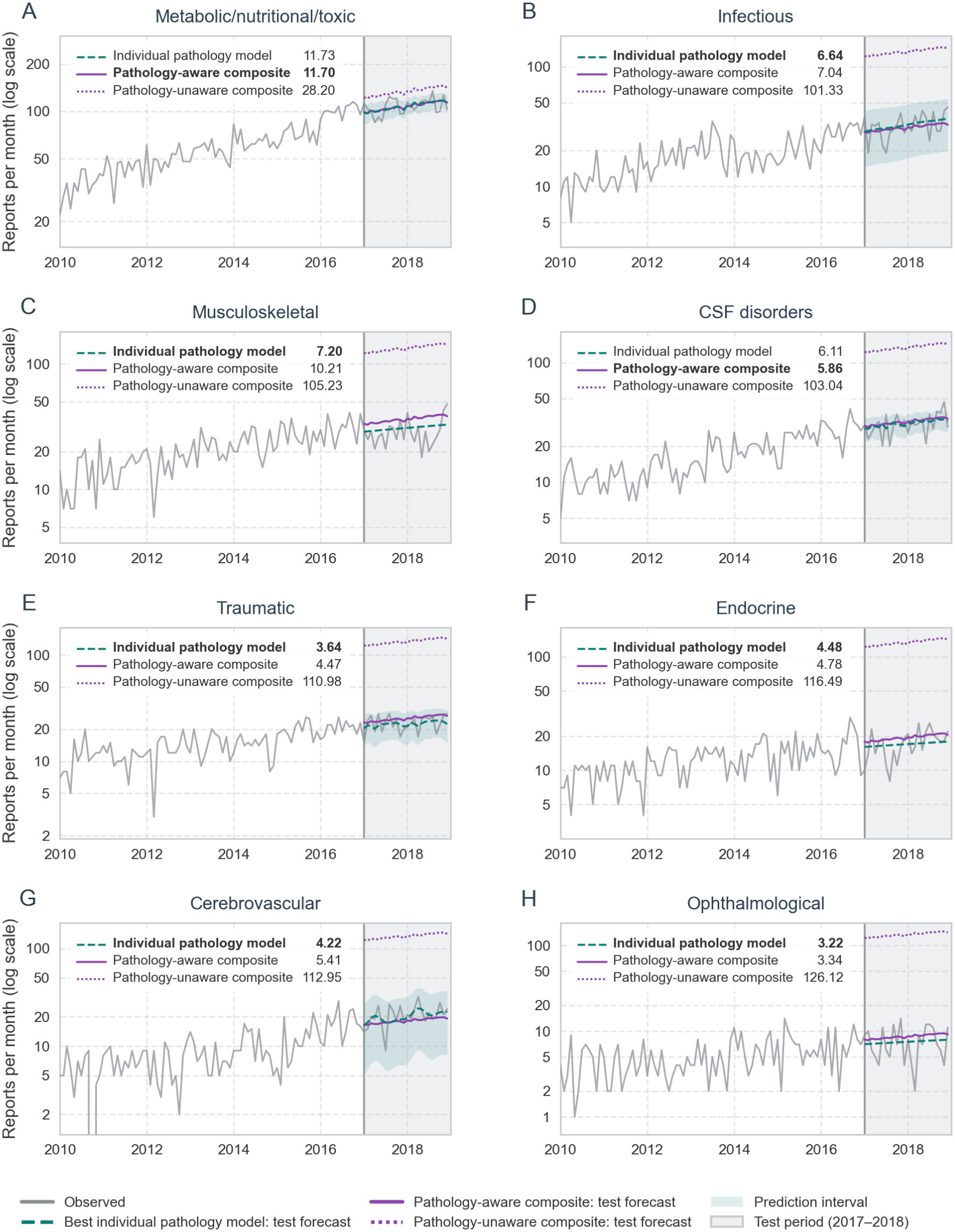
Monthly report counts, the best-performing individual pathology model and the pathology-aware and pathology-unaware composites for the eight smallest pathology domains. Conventions as in Fig. 5. Individual pathology models: A, Prophet; B, negative binomial; C, linear regression; D, Prophet; E, seasonal ARIMA; F, linear regression; G, negative binomial; H, linear regression. Vertical axes are logarithmic so that the pathology-unaware composite and the observed series can be read together. One month with no cerebrovascular reports (October 2010) cannot be shown on a logarithmic axis (G). N.B. No prediction interval is shown for linear regression. Abbreviations: ARIMA, autoregressive integrated moving average; CSF, cerebrospinal fluid; RMSE, root mean squared error.

**Table 2.** Test-period RMSE for the individual pathology models and pathology-aware and pathology-unaware composites across the sixteen domains, ordered by domain volume as in Table 1. The lowest RMSE in each row and the best mean rank are shown in bold. Mean RMSE depends on case volume, so RMSE values are not directly comparable across pathology domains (only by model choice). Mean rank is the average of within-domain ranks among the eight fitted models (1 = lowest RMSE). Both composites divide one Prophet forecast of total domain assignments. Abbreviations: ARIMA, autoregressive integrated moving average; CSF, cerebrospinal fluid; ETS, exponential smoothing; Linear, linear regression; NB-GLM, negative binomial generalised linear model; Neurodeg., neurodegenerative; RMSE, root mean squared error; SARIMA, seasonal autoregressive integrated moving average; TabPFN, Tabular Prior-data Fitted Network; Theta, Theta method.

|  | **Individual pathology models** |  |  |  |  |  |  |  | **Composite** |  |
| **Pathology Domain** | **Prophet** | **SARIMA** | **ARIMA** | **TabPFN** | **Linear** | **ETS** | **Theta** | **NB-GLM** | **Pathology-aware** | **Pathology-unaware** |
|---|---|---|---|---|---|---|---|---|---|---|
| Ischaemic | 48.82 | 45.46 | 74.17 | **38.63** | 107.60 | 41.87 | 60.78 | 49.66 | 45.05 | 291.99 |
| Post-Treatment | 31.78 | 48.13 | 41.61 | 74.95 | 73.12 | 48.25 | 43.72 | 100.99 | **30.25** | 233.40 |
| Neoplastic / Paraneoplastic | 35.13 | 34.95 | 41.71 | 51.32 | 50.79 | 50.25 | 42.31 | 80.52 | **33.04** | 178.54 |
| Neurodeg. / Dementia | 43.78 | 48.10 | 60.06 | 64.38 | 55.32 | 42.73 | 45.34 | **24.24** | 35.98 | 125.22 |
| Haemorrhagic | **16.97** | 22.31 | 22.76 | 33.18 | 40.37 | 86.67 | 19.95 | 41.37 | 17.13 | 56.20 |
| Inflammatory / Autoimmune | 30.78 | 25.33 | 34.32 | 25.73 | 57.91 | **19.22** | 31.45 | 36.51 | 33.33 | 22.81 |
| Congenital / Developmental | 15.73 | 21.91 | 16.96 | 36.23 | 24.38 | 34.28 | 19.59 | 30.08 | **15.69** | 21.89 |
| Vascular | 14.71 | 20.51 | 28.25 | 19.37 | 26.20 | 24.05 | 15.74 | 36.09 | **14.69** | 20.30 |
| Metabolic / Nutritional / Toxic | 11.73 | 18.86 | 13.05 | 20.11 | 25.03 | 48.53 | 14.16 | 28.34 | **11.70** | 28.20 |
| Infectious | 8.02 | 6.94 | 8.17 | 8.64 | 10.01 | 7.09 | 7.14 | **6.64** | 7.04 | 101.33 |
| Musculoskeletal | 8.24 | 8.51 | 7.76 | 9.12 | **7.20** | 9.33 | 8.45 | 20.08 | 10.21 | 105.23 |
| CSF Disorders | 6.11 | 6.40 | 6.67 | 6.30 | 8.19 | 6.69 | 6.48 | 9.56 | **5.86** | 103.04 |
| Traumatic | 3.99 | **3.64** | 4.29 | 4.04 | 4.46 | 3.79 | 3.72 | 5.36 | 4.47 | 110.98 |
| Endocrine | 4.63 | 4.89 | 4.72 | 4.90 | **4.48** | 4.63 | 4.63 | 5.79 | 4.78 | 116.49 |
| Cerebrovascular | 6.02 | 5.15 | 6.73 | 6.26 | 8.49 | 5.53 | 5.19 | **4.22** | 5.41 | 112.95 |
| Ophthalmological | 3.46 | 3.95 | 3.28 | 3.80 | **3.22** | 3.46 | 3.47 | 4.17 | 3.34 | 126.12 |
| **Mean RMSE** | 18.12 | 20.31 | 23.41 | 25.44 | 31.67 | 27.27 | 20.76 | 30.23 | **17.37** | 109.67 |
| **Mean Rank** | **2.63** | 3.50 | 4.56 | 5.38 | 5.63 | 4.63 | 3.50 | 6.19 | – | – |

### Comparison with a composite total-volume benchmark

The single Prophet forecast of total domain assignments, which the composite divided between domains, had an RMSE of 162.2 assignments per month, against a mean of 2,193 per month over the test period, and a MAPE of 5.6%. The resulting pathology-aware composite achieved a mean RMSE of 17.37 across the sixteen domains and outperformed the individually fitted Prophet models in eleven of sixteen domains (Table 2). In six of sixteen domains, the composite outperformed all eight individual pathology models. The pathology-unaware composite had a mean RMSE of 109.67 (difference 92.29, 95% CI 59.64 to 127.44; P < 0.0001) and was less accurate than the pathology-aware composite in fifteen of sixteen domains (Table 2). The pathology-aware composite’s mean RMSE was 0.75 lower than that of the individually fitted Prophet models, but the difference was not statistically distinguishable from zero (95% CI −2.39 to 0.70; P = 0.38). At a margin of 5% of their mean RMSE (0.91), the composite was non-inferior to the individually fitted Prophet models (one-sided P = 0.013). The composite was more accurate than ARIMA, TabPFN, linear regression, exponential smoothing, the Theta method and the negative binomial model (all P ≤ 0.023), and marginally more accurate than seasonal ARIMA (−2.94, 95% CI −6.51 to −0.01; P = 0.049; Supplementary Table S4). This depended on the forecasting model used for the total. Only the Prophet-based composite had a lower mean RMSE than Prophet fitted to each domain (Supplementary Table S5). Prophet was also the most accurate model across domains averaged over the four earlier origins (Supplementary Results). Averaged across the five forecast origins, the composite again had a lower mean RMSE than every fitted model (13.27, against 13.83 for Prophet), and at each of the four later origins a lower one than a model chosen for each domain in advance (Supplementary Tables S6 and S7). Prophet and the Theta method improved on the seasonal naïve forecast in all sixteen domains, but only they and the two ARIMA models improved on the drift forecast on average (Supplementary Table S8).

### Stability of model rankings

No domain kept the same best-performing model at all five forecast origins, and few pairs of models could be separated statistically (Supplementary Results; Supplementary Fig. S3). Starting the models in February 2000 did not change the leading model, although the composite then outperformed Prophet at four of the five origins (Supplementary Table S9). The published time-series wrapper, TabPFN-TS (TabPFN for time series; TabPFN-3 weights; Supplementary Methods), was more accurate than our TabPFN implementation but still less accurate than Prophet (mean test-period RMSE 20.41, 25.44 and 18.12; Supplementary Table S10). Switching off the seasonal part of Prophet, exponential smoothing, the Theta method and the negative binomial model changed their back-test mean RMSE variably (between −7.9% and 2.4%), and Prophet remained the most accurate, indicating little benefit from seasonal terms (Supplementary Table S11). When each study was counted once, divided equally between the number of pathology domains it named (Supplementary Table S12), the same seven domains gained share and the same four lost it, and the composite again had a lower mean RMSE than each fitted model; thus, neither finding depended on counting a study in every domain it named (Supplementary Results).

## Discussion

In a large neuroradiological reporting dataset spanning 19 years of routine clinical work at a single tertiary UK centre, we catalogued reports into sixteen pathology domains, identified changes in reporting volume over time both as a whole and within these pathology domains, and benchmarked eight forecasting methods against naïve and composite benchmarks over a 24-month held-out period. In doing so, we found that imaging demand rose substantially across every pathology domain. Moreover, while workload volume changes did differ across domains, most caseload growth reflected increases in total domain assignments rather than any specific change in case mix.

Seven domains gained a relative share of all domain assignments (cerebrovascular, metabolic/nutritional/toxic, CSF disorders, haemorrhagic, post-treatment, vascular and congenital/developmental), and four lost relative share (endocrine, neurodegenerative/dementia, ischaemic and traumatic), although they too grew in absolute terms. Many of these shifts align with broader changes in clinical medicine over the period, from both the imaging referrer and the radiology department. For example, with improved treatments for neurological and neurosurgical disease^25^, as well as increased use and availability of imaging^26^, more treated patients would have remained under imaging surveillance. A trial in ruptured aneurysms found better outcomes with endovascular coiling than with surgical clipping^27^, and coiled aneurysms were increasingly followed up by magnetic resonance angiography^28^. Equally, with increased imaging availability, the radiology department itself may encourage further imaging follow-up^29^, whether due to diagnostic uncertainty or new findings that become more apparent with higher-resolution MRI sequences^30^. For example, updated volumetric imaging sequences, which allow post-treatment changes to be assessed in greater detail than earlier anisotropic protocols, are now recommended for brain tumour follow-up^31^. Moreover, one should also consider the bidirectional interplay among improved imaging technology, increased scan availability, greater reliance on imaging assessments, and new discoveries about the imaging appearances of certain diseases. For example, susceptibility-weighted imaging, introduced within this study window^32^, reveals cerebral microbleeds that conventional sequences often miss^33^. One could reasonably infer that this bidirectional interplay between clinical care and imaging practices made such findings possible.

These findings have important implications for operational planning of medical imaging services. The imaging department is a critical support system to many medical and surgical subspecialties, where demand has continued to outpace resources for some time. Studies at this centre grew substantially between 2002 and 2018, and the Royal College of Radiologists reports a 32% shortfall in consultant clinical radiologists in the United Kingdom, projected to reach 40% by 2030^34^. To that end, and as others recommend when planning imaging capacity^8,35^, forecasting an imaging department’s operational demand may be critical in order to provide the best possible support to medical and surgical treating teams and, in turn, the best possible patient care. Although we anticipated that pathology-level forecasting models would be best suited to this, we found that forecasting total volume was in fact non-inferior to the most accurate pathology-level model, Prophet, at a margin chosen after the main comparison. Specifically, a single Prophet forecast of total domain assignments, apportioned by fixed case mix, outperformed each individually fitted model in most domains, and each fitted model was, on average, less accurate than it. Without knowledge of the pathology domains, the same forecast was far less accurate. Case mix did not consistently improve forecasts of overall imaging volume, but it was essential for forecasting what that imaging would consist of, which may have implications for subspecialty staffing, training, and scanner protocols, given that on-call neuroradiology workload has grown in both complexity and the number of scans undertaken^36^. Where case mix changes quickly, for example at a centre with a new or expanding pathology-specific service (e.g. neuro-oncology), fixed shares would be less accurate. The composite needs only a forecast of the total and recent shares, so any centre can compare it with pathology-level models on its own data. Model selection should also reflect the relative costs of over- and under-forecasting. If under-provision of reporting capacity costs more than over-provision, whether in financial costs, patient outcomes, or workforce effectiveness, a model that tends to over-forecast may be preferable.

We also considered the effect of model architecture itself, an area in which methodological advances have been made in recent years, at least in part through machine learning and artificial intelligence. Of the architectures under study, Prophet had the lowest average error on the test period and across the back-test, but our three leading test-period models (Prophet, seasonal ARIMA and the Theta method) could not be distinguished from one another by rank, and no domain retained the same leading model across five forecast origins. Put differently, a department planning its service need not necessarily apply the newest machine-learning model; indeed, widely available conventional statistical methods were at least as accurate in most domains.

Prior work has shown the feasibility of time-series forecasting for emergency department arrivals and occupancy^37,38^. The same was true when demand was split by triage acuity. In a comparison of four methods, none were best in every category^39^. These findings align with our observation that no model was best across all pathology domains. Demand forecasting has mostly been conducted for whole departments or broad service categories rather than the pathology domains under study. Previous research has forecast daily computed tomography and MRI examination volumes at a single institution^40^, total and unselected radiology studies^41^, radiotherapy attendance^42^ and daily emergency department arrivals^43^. Although these are the closest examples to our work, all forecast more general throughput rather than imaging practices for subspecialty teams working on different diseases, negating the ability to evaluate changes in specific clinical practice.

This study has both strengths and limitations. We used a large pathology-level forecasting dataset, derived by NLP from 19 years of neuroradiology studies performed at a large London neurology and neurosurgery specialist centre with a national UK referral catchment. We compared all models under a single protocol on the same test period, with CIs for each error, allowance for correlation between the sixteen domains, repetition from five forecast origins, and correction for multiple testing of growth, share and Diebold–Mariano results. However, there are several limitations. First, all sixteen series relied on an NLP pipeline, Neuradicon^11^, whose performance was validated previously. To our reassurance, this achieved a micro-averaged F1 score of 0.94 on held-out reports, and 0.96 on later, prospectively collected reports. Second, the sixteen domains were not statistically independent. Indeed, studies often carried more than one domain, and the monthly series were correlated. We would caution against analyses or interpretations that treat the domains as entirely independent. Third, the findings come from MRI at one tertiary neuroscience centre and one extraction workflow over a pre-pandemic window. Assessing generalisability to other centres will require future research. As part of the irrevocable anonymisation process, the data export contained no demographic fields, so we could not examine demand by sex, age or ethnicity. The pathology-level forecasts were tested only up to 24 months ahead, and we would generally caution against reliance beyond that, due to the autoregressive nature of some of these models and increased uncertainty, both quantifiable and unquantifiable, from longer time-series estimates, a limitation common to all time-series modelling in general, and not just that which is presented here. Fourth, the series counted completed studies, not referrals, patients or incident disease. Studies per patient per calendar year rose over the study period, so changes in workload reflect both more frequent imaging of existing patients and new referrals. Because we could directly catalogue post-treatment imaging, we anticipate this has disaggregated the two to some extent, but since not all follow-up imaging occurs after treatment (for example, watchful waiting of a low-grade neoplasm^44^), this will not be fully accounted for, a limitation beyond our control with the software at hand. Fifth, growth in the domain series may also reflect how reports were written rather than what was imaged. For instance, if radiological practice in 2000 typically reported a brain tumour study as ‘stable disease’, but in 2018 it was reported as ‘stable appearances of the brain tumour’, only the latter would be encoded as a neoplastic/paraneoplastic study. To evaluate this, we reviewed randomly selected reports from across the study period and judged a change in reporting style unlikely to be a major source of bias. However, we cannot definitively exclude a contribution, since reports named more pathology per study over time.

In conclusion, in a large-scale assessment of 212,806 MRI head studies between 2000 and 2018 at our UK tertiary neurology and neurosurgery centre, we found that demand grew substantially across every pathology domain; however, this growth largely reflected a rise in total domain assignments rather than a change in case mix. Case mix nonetheless changed significantly, including rising shares of cerebrovascular, post-treatment, haemorrhagic, vascular, and metabolic/nutritional/toxic pathology. Pathology domains did not consistently improve forecasts of total imaging volume, but were essential to forecast subspecialty case mix. For hospital operational planning, a Prophet forecast of total volume apportioned by recent case mix had, on average, a lower error than each model fitted to each pathology separately, and we encourage using such technologies to better anticipate rising medical imaging demand. Future work should evaluate such systems across other hospitals and healthcare systems.

## Data Availability

The report text and study-level data derive from patient records held under NHS information governance and cannot be shared. The Neuradicon NLP framework used to derive the pathology domains is openly available at https://github.com/high-dimensional/neuradicon.

## Acknowledgements

JKR and JHS are supported by the Medical Research Council (MR/X00046X/1 and UKRI1389). PN is supported by the Wellcome Trust (213038/Z/18/Z). HW is supported by the Guarantors of Brain.

We used Claude to help write code, systematically review the literature, critique our analysis, and identify aspects of our text that should be revised to maximise statistical and inferential rigour. The authors checked all AI-assisted code, references and text, and take full responsibility for the content of this article.

## Contributors

MJA led all data analysis and wrote the initial draft. HW contributed to Neuradicon data acquisition and supported the analysis. MZ supported the time-series analysis. JHS critically assessed the manuscript for statistical practice. TY and RJ contributed to conceptualisation and to review and editing of the manuscript. PN provided infrastructural and governance support and funding, and contributed to Neuradicon data acquisition. JKR led the study and was responsible for conceptualisation, design, data analysis, manuscript drafting and funding. MJA, HW, PN, and JKR accessed and verified the underlying data. All authors have contributed to the writing of the manuscript and have read and approved the final version.

## Supplementary material

## Supplementary Methods

### Cohort definition

Seven of 384,172 studies had no examination date, one was dated before 1 January 2000, and 171,358 were dated after 31 December 2018. These were excluded from subsequent analysis. The flow is shown in Fig. S1. Procedure names were recorded only from November 2013 (107,350 studies in the window), and the export contained no demographic fields.

We excluded the first 24 months of the study window from modelling for two data-quality reasons. First, January 2000 contained only 148 studies compared with a monthly mean of 332 for 2000, indicating incomplete capture; second, the cerebrovascular series departed from the other domains over 2000–2001, consistent with an early change in coding or capture.

As an additional qualitative review, we read 500 randomly selected reports, stratified by year, from across the study period. For each, we assessed whether the pathology domains assigned matched the report and whether reporting style differed by year. We found no systematic labelling errors and no material change in reporting style over time.

### Model specifications

Autoregressive integrated moving average (ARIMA), seasonal ARIMA, exponential smoothing and the negative binomial model were tuned on the final 12 months of the training period and then refitted to the full training period; linear regression, the Theta method and Prophet were run at library defaults, and TabPFN (Tabular Prior-data Fitted Network), which is pre-trained and whose weights are not updated for each series, used its default settings. We applied TabPFN through our own month-by-month forecasting procedure, with settings fixed in advance (seed sensitivity in Supplementary Results). We also ran the published time-series wrapper, TabPFN-TS (TabPFN for time series)^1^, as an additional sensitivity analysis.

We implemented linear regression as a simple baseline using scikit-learn^2^. Here, we fitted an ordinary least-squares line to the monthly counts against an integer time index, with no seasonal, lag or other terms.

Exponential smoothing used the Holt–Winters formulation^3,4^. We selected the combination of trend (additive or none), damping, and seasonality (additive, multiplicative where the series was strictly positive, or none) on the final 12 months of the training period. Damping was not combined with multiplicative seasonality. The selected configuration was then refitted to the full training period. Its 95% prediction interval was the forecast ± 1.96 times the standard deviation of the in-sample residuals. Any fit whose optimiser did not converge, in selection or in the final refit, was refitted with two other optimisers (SLSQP and trust-constr), and the converged fit with the lowest sum of squared errors was kept.

The Theta method^5^ was applied with a seasonal period of 12 months. A series was deseasonalised only if the default seasonality test of the statsmodels^6^ implementation indicated seasonality, multiplicatively or, where the series contained zero counts, additively. The negative binomial generalised linear model included a linear time trend and seasonal terms made of pairs of sine and cosine waves. The number of wave pairs (between one and three) was selected on the same final 12 months of the training period as described above. We included this model because counts in the smaller domains were low, and models that assume normally distributed errors can return prediction intervals below zero. Its 95% prediction interval was the forecast ± 1.96 standard deviations under the fitted negative binomial variance (mean + α × mean²), with the lower limit truncated at zero. Where the dispersion estimate did not converge, we used a Poisson model instead.

ARIMA and seasonal ARIMA^7^ were implemented in statsmodels^6^ (SARIMAX, with the stationarity and invertibility constraints switched off), as were the exponential smoothing, Theta and negative binomial models. The final 12 months of the training period were reserved as an internal validation window, and a candidate shortlist was assembled from five fixed reference orders, (2,1,2), (1,1,1), (1,1,0), (0,1,1) and (3,1,1), each paired for seasonal ARIMA, with seasonal order (1,1,1,12) or (0,1,1,12). The order with the lowest Akaike information criterion^8^ found by the stepwise algorithm of Hyndman and Khandakar, as implemented in pmdarima 2.1.1^9^ (p, q ≤ 4, P, Q ≤ 2, with d and D selected by test), was added to this shortlist, giving eleven candidates per domain for seasonal ARIMA. The candidate with the lowest validation root mean squared error (RMSE) was then refitted to the full training period. Their 95% prediction intervals were those of the fitted models, as returned by statsmodels. No ARIMA or seasonal ARIMA model included a constant or drift term; the stepwise search included one, but only its order was kept. Test-period data were never used for model or parameter selection and were held out entirely. Orders were selected on accuracy up to 12 months ahead although forecasts ran to 24 months, because a 24-month validation window would have left only 156 months for fitting.

Prophet^10^ was run at package defaults, with only the prediction interval width set (0.95). Negative point forecasts of every model were set to zero before scoring.

At each back-test origin, the tuned models’ settings (ARIMA and seasonal ARIMA orders, the form of exponential smoothing and the number of seasonal terms in the negative binomial model) were selected again on the final 12 months before that origin. TabPFN’s training rows began in January 2004 (February 2002 in the start-date sensitivity analysis, Table S9), and it therefore had 60 rows at the December 2008 origin.

We used the TabPFN-3^11,12^ tabular foundation model through its regression interface. Each month was described by 46 features, mostly computed from the preceding 24 months: the 24 raw lagged counts; the mean and standard deviation over the last 3, 6, 12 and 24 months, and the maximum and minimum over the last 3 months; five differences between the latest month and earlier months (t−1 against t−2, t−3, t−4, t−7 and t−13); linear trend slopes over the trailing 6 and 12 months; the calendar month, as a number and also as a sine and a cosine so that December and January sit next to each other; and the year-on-year change with its proportional equivalent (the change divided by the count 13 months earlier plus one; the year-on-year change was the same as the t−1 against t−13 difference, so the 46 features included one duplicate). We standardised (z-scored) all features using the training period before feeding them into the model, and fitted TabPFN once on the training period’s feature and target pairs. Because each row needed the preceding 24 months, the pairs began in January 2004 (156 months). We then forecast one month at a time along 50 simulated paths (an autoregressive Monte Carlo rollout). Each step’s forecast was the median of TabPFN’s predictive distribution. At each step, random Gaussian noise was added independently to each path (standard deviation 0.8 × the standard deviation of month-to-month changes over the last 24 training months), negative values were set to zero, and each path’s predicted value was added to its own history before the next step. The final reported forecast was the median across the 50 paths (with 5th and 95th percentiles kept for plotting). The feature set, lag depth (24 months), number of paths (50) and noise multiplier (0.8) were fixed in advance.

For the main analysis, we did not use the published time-series wrapper, TabPFN-TS. During development, we could not run TabPFN-TS in our local computing environment, and its cloud service would have required sending data to an external commercial service, which our governance did not permit, so we applied the TabPFN regressor directly as described above. We later ran TabPFN-TS locally as a sensitivity analysis after its code repository was updated and it could run without issue. TabPFN-TS forecasts every month of the horizon at once from time-only features: a running index, calendar features including the year, and seasonal features at periods it detects in the series. It uses no lagged values and no simulated paths. We ran tabpfn-time-series 1.3.0 in local mode with its telemetry switched off, and no data left the local computing environment. Because the package required a later version of tabpfn than the main analysis used, it ran in a separate environment (Python 3.12.7, tabpfn 9.2.0, torch 2.9.1). For each domain, it was given the training period (January 2002 to December 2016) and forecast the test period; at each of the five back-test origins, it was given the series up to that origin and forecast the next 24 months. The forecast was the median of its predictive distribution (the package default), with negative values set to zero as for the other models. No setting was tuned. We ran it three times: with the TabPFN-3 weights of our implementation (tabpfn-v3-regressor-v3_default.ckpt), with the package’s default TabPFN-3.5 weights and with the earlier TabPFN-2.5 weights.

### Software and reproducibility

All analyses other than TabPFN-TS were performed in Python 3.12.7 using prophet 1.3.0, statsmodels 0.14.6, pmdarima 2.1.1, scikit-learn 1.7.2, tabpfn 8.1.0, torch 2.9.1, NumPy 2.3.5^13^, SciPy 1.16.3^1^^4^, pandas 2.3.3^1^^5^ and tqdm 4.69.0, with figures produced in Matplotlib 3.10.9^16^ and seaborn 0.13.2^17^. TabPFN inference was performed on an Apple silicon Mac using the Metal Performance Shaders backend of PyTorch. Every analysis used a single fixed random seed (20260823). The TabPFN forecasts and the back-test and sensitivity analyses derived their own seeds from it.

### Naïve and composite benchmarks

The two naïve benchmarks were fitted on the training period only. These were: 1) a seasonal naïve forecast (the training-period pattern of the final 12 months, repeated across the test horizon) and 2) a drift forecast (the final training observation extrapolated by the mean historical increment). The composite benchmark is the top-down approach to hierarchical forecasting, with proportions taken from recent history^18^. The pathology-unaware composite split the same total forecast equally across the sixteen domains. To separate its two error sources, we recomputed the composite with the true total instead of the forecast and the true monthly case mix instead of the fixed shares. Both used information not available at the time of forecasting and showed only where the error arose. To establish if a model could have been selected for each domain in advance, after the first origin we took the fitted model with the lowest mean RMSE in that domain at earlier origins and compared its accuracy with that of the composite.

### Pathology-aware and pathology-unaware forecasts of total studies

The pathology-unaware forecast came from one model fitted to the total. For the pathology-aware forecast, we divided the studies into seventeen series that added up to the total (the sixteen domains, with a study naming several domains divided equally between them, and the studies naming none), fitted the same model to each, and summed the seventeen forecasts. We compared the two forecasts at the five forecast origins with a Diebold–Mariano test on errors pooled over the origins, Benjamini–Hochberg-adjusted across the seven models whose forecasts differed, and with a bootstrap 95% interval for the difference in mean RMSE that resampled the origins and, within each, blocks of 3 months (10,000 resamples). To examine longer horizons, we also forecast 60 months ahead from the three origins that allowed it (December 2008, 2010, and 2012).

### Statistical comparison

For each model’s RMSE and mean absolute error (MAE) in each domain, we calculated 95% confidence intervals (CIs) with a moving-block bootstrap (2,000 resamples; block length 3 months), resampling consecutive months to preserve correlation between neighbouring months^19^. The moving-block bootstrap needs a block length, the number of consecutive months resampled together. The main analysis used 3 months, the cube root of the 24 test months rounded to the nearest whole number. The choice made little difference: with block lengths of 2, 3, 4, and 6 months, the 95% interval for RMSE was, on average, 46%, 47%, 47%, and 45% as wide as the RMSE itself across all models and domains (500 resamples for each). The intervals were percentile intervals that resampled the 24 test months with the forecasts held fixed, so they did not include the uncertainty of fitting the models.

Diebold–Mariano tests compared the squared errors of each pair of models, using a Newey–West variance estimate^20^ with the Harvey–Leybourne–Newbold small-sample correction^21^ applied as an approximation. A single forecast origin gave only 24 strongly correlated errors, too few for this test, so we pooled the errors from the five back-test origins (120 paired errors per domain) and set the variance estimate and the small-sample correction for a 24-month horizon (23 lags), the most conservative choice for errors pooled over horizons of 1 to 24 months.

To describe how much the sixteen domains overlapped, we calculated the mean pairwise Spearman correlation between the month-to-month changes in their series (January 2002 to December 2018). It was 0.155. If every pair of domains were correlated to that degree, the sixteen series would carry about as much independent information as 4.8 independent series (16 divided by a design effect of 1 + 15 × 0.155 ≈ 3.32). With a linear trend removed from each series instead, the correlation was 0.402 (about 2.3 independent series); it was higher because the domains grew roughly exponentially, so a straight line left their shared curve in every series. These figures were descriptive. The pairwise comparisons did not rely on them; they used the two-way cluster bootstrap described in the main Methods^22^.

## Supplementary Results

### Sensitivity analyses of growth and case mix

From the monthly slope β, we obtained annual growth as exp(12β) − 1 and the fold change across the n = 204 months as exp(β(n − 1)). We checked the growth and case-mix estimates as follows. First, we examined the part of each domain’s growth that came from growth in studies, including those that named no pathology. Studies grew more slowly than domain assignments (12.7% against 16.0% per year), because reports named more pathology over time: between 2000 and 2018 the share of studies naming any pathology rose from 51.1% to 60.8%, and the number of domains named per such study from 1.43 to 1.74. The median percentage of a domain’s growth that came from growth in studies was 77.8%, and fourteen of the sixteen domains grew faster than studies did. This did not affect the share changes reported in the main text, which compared the domains to one another. Studies per patient per calendar year rose from 1.06 in 2000 to 1.50 in 2018. Second, we fitted a Poisson model to the monthly counts without adding one. Growth rates ranged from 10.7% to 19.7% per year, compared with 10.6% to 20.0% in the main analysis. Third, we re-estimated each domain’s change in share from the straight lines fitted to the logarithm of the counts plus one, as the difference between the domain’s slope and the total’s. Every domain’s share moved in the same direction as in the main analysis except neoplastic/paraneoplastic pathology, which changed little under either estimate. The split in main-text Table 1 uses the log-linear slopes, so its share part can differ from the Poisson estimate, in sign where that estimate is near zero. Thirteen domains changed share significantly rather than eleven: ophthalmological, infectious and inflammatory/autoimmune pathology lost share (by 3.6%, 2.2% and 1.9% per year; all adjusted P ≤ 0.0062), and cerebrovascular pathology did not change significantly (0.9% per year; adjusted P = 0.22). The two estimates differed most in the three domains with the most months of zero counts (cerebrovascular, ophthalmological and musculoskeletal pathology), which the Poisson model handles without adding one. Fourth, we re-estimated growth with other estimators. A negative binomial model gave 10.8% to 19.8% per year, a robust (Theil–Sen) line 10.2% to 19.6% and a fit to yearly totals 11.3% to 21.6%. Growth was not constant in every domain. Fitted separately to 2002–2009 and 2010–2018, it slowed significantly in four domains (vascular, post-treatment, musculoskeletal and ophthalmological pathology; Benjamini–Hochberg-adjusted P ≤ 0.0023) and did not change significantly in the other twelve, so the reported rates are period averages.

### Stability of model rankings

No domain kept the same leading model at all five origins. Prophet had the best mean rank (3.11) and the lowest mean RMSE of the fitted models across origins (Table S6). Of the 448 pairwise Diebold–Mariano tests, two remained significant after Benjamini–Hochberg correction (adjusted P = 0.039 and 0.00072), favouring seasonal ARIMA and Prophet over linear regression. A test-period Friedman test indicated that the models did not all perform equally (χ² = 27.77, df = 7, P = 0.00024), although the domain series were correlated (mean pairwise Spearman correlation of month-to-month changes 0.155; Supplementary Methods). Using a test-period two-way cluster bootstrap, eight of the 28 model pairs were distinguishable, with no clear difference among Prophet, seasonal ARIMA, and the Theta method (Fig. S3), although on squared error across the back-test, Prophet separated from every other model. As a further check on the back-test, we resampled the sixteen domains with replacement (100,000 resamples) and recomputed the mean squared-error difference between each pair of models over the 80 domain–origin combinations. Sixteen of the 28 pairs were separated: Prophet from all seven other models, seasonal ARIMA from the six other than Prophet, the Theta method from ARIMA and linear regression, and TabPFN from linear regression. This comparison used squared errors on their original scale and was therefore dominated by the largest domains. Pooled Diebold–Mariano tests of the composite against each fitted model across the five origins (128 tests) gave twelve that were significant after Benjamini–Hochberg correction^23^, all in favour of the composite.

### Sensitivity of the composite benchmark

We also rebuilt the composite with each of the other seven models forecasting the total. Except for exponential smoothing, each composite was at least as accurate as its base model fitted to each domain. Only the Prophet-based composite was more accurate than Prophet fitted to each domain. Varying the share window between 12, 24 and 36 months changed mean RMSE by 3.1% or less (Table S5). Given the true totals, the composite’s mean RMSE fell from 17.37 to 13.68; given the true monthly case mix instead, it fell to 10.17.

We chose Prophet to forecast the total because it was the most accurate model across the sixteen domains. As that choice used the test data, we checked it at the four earlier back-test origins, whose forecast windows all ended by December 2016. Under the same assessment criteria, Prophet would have been chosen there too, since we found it had the lowest mean RMSE of the eight models across the sixteen domains (12.76, against 13.92 for seasonal ARIMA, the next lowest) and the best mean rank. Exponential smoothing forecast the total itself marginally more accurately at those origins (mean RMSE 112.9, against 116.9 for Prophet) but was the least accurate over the test period (603.1 against 162.2; Table S5).

### Sensitivity of the TabPFN rollout

We tested how much the TabPFN results depended on chance by repeating them with ten random seeds, each with 20 paths rather than 50; per-domain RMSE varied across seeds, with a median coefficient of variation of 5.0%, highest in haemorrhagic pathology (12.2%). Prophet had the best mean rank across all seeds, and TabPFN’s mean rank stayed between 4.5 and 5.7.

### TabPFN-TS

With the TabPFN-3 weights, TabPFN-TS had a lower test-period RMSE than our TabPFN implementation in thirteen of sixteen domains and a lower RMSE than Prophet in six (Table S10). Ranked alongside the eight models in the main-text Table 2, it had the third-lowest mean RMSE, the second-best mean rank (3.56, against 3.00 for Prophet) and the lowest RMSE in one domain (vascular). Its back-test mean RMSE (16.75) also fell between our implementation (17.94) and Prophet (13.83). It led in three of the 80 domain–origin combinations, and no domain kept one leading model at every origin. With the other two weight sets, the test-period and back-test means were also lower than our implementation’s and higher than Prophet’s (Table S10).

### Seasonal components

Switching off the seasonal component did not change which model was most accurate. To test whether the models that account for seasonality ranked higher because of genuine seasonal effects, we refitted Prophet, exponential smoothing, the Theta method and the negative binomial model at the five back-test origins with the seasonal component switched off and nothing else changed: Prophet without yearly seasonality, exponential smoothing selected among its non-seasonal forms, the Theta method without deseasonalisation and the negative binomial model with a time trend only. Without it, mean back-test RMSE rose slightly for Prophet (2.4%) and the Theta method (1.5%) and fell for exponential smoothing (7.9%) and the negative binomial model (1.2%), and Prophet without seasonality still had the lowest mean RMSE of all models (Table S11). Of the four models, the change was significant across the sixteen domains only for the negative binomial model, which was more accurate without seasonal terms in fourteen domains (adjusted P = 0.0038); exponential smoothing was more accurate without them in thirteen (adjusted P = 0.056). Seasonal ARIMA had a lower mean RMSE than ARIMA, but the two selected their orders separately, so we could not attribute the difference to seasonality alone.

### Forecasts of total studies

Over the test period, exponential smoothing had the lowest RMSE of the pathology-aware forecasts (145.7; Table S2). Averaged over the five forecast origins, the pathology-aware forecast had the lower mean RMSE for three of the seven models whose two forecasts differed (seasonal ARIMA, ARIMA and exponential smoothing). No model’s two forecasts differed significantly by the Diebold–Mariano test, although the bootstrap 95% CIs for the difference in mean RMSE, which are approximate with five origins and unadjusted, excluded zero for three models, in opposite directions (Table S2). The pathology-unaware negative binomial model had the lowest mean RMSE (115.0). Over months 25 to 60 of the 60-month forecasts, the pathology-aware forecast had the lower mean RMSE for two of the seven models (ARIMA and exponential smoothing). For exponential smoothing, the pathology-aware forecast was more accurate at all three origins (mean RMSE 254.1 against 322.6). The lowest mean RMSE was again for the pathology-unaware negative binomial model (126.7), followed by pathology-unaware Prophet (152.4, vs 158.2 for pathology-aware). We did not test models that take the pathology series as inputs to a model of the total, or horizons beyond 60 months.

### Studies naming several pathology domains or none

Of the 212,806 studies, 89,577 (42.1%) named no pathology domain, 66,919 (31.4%) one, 37,528 (17.6%) two and 18,782 (8.8%) three or more (Table S12). These domains were not mutually exclusive. Studies naming a pathology carried a mean of 1.66 domains each; 56,310 carried two or more, and three carried eight. The pipeline classed the report as normal or normal for age in 40,057 studies naming none (18.8% of all studies), which we defined as normal studies. Normal studies grew by 7.4% per year (95% CI 5.8% to 9.1%; P < 0.0001), and their share of all studies fell by a relative 5.0% per year (95% CI 4.2% to 5.7%; P < 0.0001; estimated as for the pathology domains, with all studies as the offset), from 29.7% in 2000 to 12.6% in 2018 (main-text Figs. 3 and 4A). As a sensitivity analysis, we counted each study once, so that a study naming k domains added 1/k to each. Every domain still grew significantly (8.5% to 19.1% per year; median 14.1%), and the same seven domains gained share and the same four lost it. The composite again had a lower mean RMSE than each fitted model over the test period (11.15, against 11.24 for Prophet; difference −0.09, 95% CI −1.07 to 0.85) and across the five forecast origins (8.28 against 8.47). Although the composite had the lower error, the interval for these series was too wide to exclude a 5% difference over the single test period (upper limit 0.85, against a margin of 0.56; one-sided P = 0.086).

## Supplementary Tables

**Table S1.** Model configurations selected in each pathology domain. Configuration selected for each tuned model at the December 2016 origin. Exponential smoothing is given as trend, damping, seasonality (A additive, M multiplicative, N none, d damped; blank, not damped); ARIMA and seasonal ARIMA as (p,d,q)(P,D,Q,s); the negative binomial model as the number of pairs of sine and cosine waves. Linear regression, the Theta method, Prophet and TabPFN have no selected configuration. Abbreviations: ARIMA, autoregressive integrated moving average; CSF, cerebrospinal fluid; TabPFN, Tabular Prior-data Fitted Network.

| **Pathology Domain** | **Exponential smoothing** | **Negative binomial** | **ARIMA** | **Seasonal ARIMA** |
|---|---|---|---|---|
| Ischaemic | A,,M | 3 | (3, 1, 1) | (3, 1, 1)(0, 1, 1, 12) |
| Post-Treatment | A,,A | 3 | (3, 1, 1) | (0, 1, 1)(1, 0, 1, 12) |
| Neoplastic / Paraneoplastic | A,,M | 3 | (2, 1, 2) | (1, 1, 0)(0, 1, 1, 12) |
| Neurodegenerative / Dementia | A,,M | 2 | (1, 1, 1) | (3, 1, 1)(1, 1, 1, 12) |
| Haemorrhagic | A,,M | 3 | (1, 1, 0) | (1, 1, 0)(1, 1, 1, 12) |
| Inflammatory / Autoimmune | A,,M | 2 | (3, 1, 1) | (0, 1, 1)(0, 1, 1, 12) |
| Congenital / Developmental | A,,M | 3 | (3, 1, 1) | (1, 1, 1)(1, 1, 1, 12) |
| Vascular | A,,A | 3 | (1, 1, 0) | (1, 1, 0)(1, 1, 1, 12) |
| Metabolic / Nutritional / Toxic | A,,M | 3 | (3, 1, 1) | (3, 1, 1)(1, 1, 1, 12) |
| Infectious | A,,N | 1 | (1, 1, 0) | (2, 1, 2)(0, 1, 1, 12) |
| Musculoskeletal | A,d,N | 1 | (1, 1, 1) | (1, 1, 1)(1, 1, 1, 12) |
| CSF Disorders | A,,N | 2 | (0, 1, 1) | (0, 1, 1)(1, 1, 1, 12) |
| Traumatic | A,,N | 1 | (0, 1, 1) | (0, 1, 1)(0, 1, 1, 12) |
| Endocrine | A,,A | 2 | (1, 1, 1) | (0, 1, 1)(0, 1, 1, 12) |
| Cerebrovascular | N,,A | 2 | (1, 1, 0) | (1, 1, 0)(0, 1, 1, 12) |
| Ophthalmological | A,,A | 2 | (1, 1, 1) | (2, 1, 2)(1, 1, 1, 12) |

**Table S2.** Forecasts of total monthly studies. Each model forecast the number of MRI head studies per month, each study counted once whether or not its report named a pathology. This was done with two approaches: 1) pathology-unaware, or 2) pathology-aware (Supplementary Methods). The five origins are those of Table S6, with forecasts 24 months ahead. The difference in mean RMSE is given with its bootstrap 95% CI (approximate with five origins; unadjusted), and the adjusted P value is from a Diebold–Mariano test of the two forecasts. Months 25 to 60 are forecasts 60 months ahead from three origins. For each model, the lower of each pair of values is shown in bold. Abbreviations: ARIMA, autoregressive integrated moving average; CI, confidence interval; ETS, exponential smoothing; Linear, linear regression; MAPE, mean absolute percentage error; NB-GLM, negative binomial generalised linear model; RMSE, root mean squared error; SARIMA, seasonal autoregressive integrated moving average; TabPFN, Tabular Prior-data Fitted Network; Theta, Theta method.

|  | **Prophet** | **SARIMA** | **ARIMA** | **TabPFN** | **Linear** | **ETS** | **Theta** | **NB-GLM** |
|---|---|---|---|---|---|---|---|---|
| Test-period RMSE, pathology-unaware | **190.1** | **162.7** | 303.9 | 232.2 | 439.9 | 158.0 | **210.6** | **153.4** |
| Test-period RMSE, pathology-aware | 218.2 | 168.8 | **271.4** | **162.7** | 439.9 | **145.7** | 212.8 | 155.3 |
| Test-period MAPE (%), pathology-unaware | **7.2** | **5.9** | 11.2 | 8.7 | 19.0 | 6.0 | **7.5** | 5.7 |
| Test-period MAPE (%), pathology-aware | 8.4 | 6.1 | **9.9** | **6.3** | 19.0 | **5.4** | 7.6 | **5.6** |
| Five origins: mean RMSE, pathology-unaware | **119.7** | 134.8 | 247.3 | **161.4** | 236.4 | 133.5 | **162.3** | **115.0** |
| Five origins: mean RMSE, pathology-aware | 128.4 | **133.8** | **235.9** | 169.6 | 236.4 | **126.3** | 169.8 | 119.5 |
| Five origins: difference (pathology-aware minus pathology-unaware) | 8.7 | −1.0 | −11.4 | 8.2 | – | −7.1 | 7.5 | 4.5 |
| 95% CI of the difference | 0.3 to 19.3 | −6.5 to 5.1 | −23.1 to −1.3 | −32.1 to 37.1 | – | −26.5 to 14.4 | 2.2 to 17.8 | −12.2 to 21.1 |
| Origins at which pathology-aware was more accurate (of five) | 1 | 3 | 4 | 1 | – | 3 | 0 | 1 |
| Adjusted P | 0.44 | 0.77 | 0.34 | 0.77 | – | 0.77 | 0.15 | 0.77 |
| Months 25 to 60: mean RMSE, pathology-unaware | **152.4** | **265.8** | 532.7 | **413.6** | 321.3 | 322.6 | **366.6** | **126.7** |
| Months 25 to 60: mean RMSE, pathology-aware | 158.2 | 268.7 | **530.3** | 447.5 | 321.3 | **254.1** | 380.0 | 162.6 |
| Origins at which pathology-aware was more accurate (of three) | 0 | 1 | 2 | 0 | – | 3 | 0 | 1 |

**Table S3.** Performance of all models in all pathology domains. Test-period RMSE and MAE with moving-block bootstrap 95% confidence intervals (block length 3 months, 2,000 resamples), MAPE and R² for every model and domain. R² compares each forecast with the mean of the test period, which is not known in advance; a negative value means the forecast was less accurate than that mean. The best value of each measure in each domain is shown in bold. Abbreviations: ARIMA, autoregressive integrated moving average; CI, confidence interval; CSF, cerebrospinal fluid; ETS, exponential smoothing; Linear, linear regression; MAE, mean absolute error; MAPE, mean absolute percentage error; NB-GLM, negative binomial generalised linear model; R², coefficient of determination; RMSE, root mean squared error; SARIMA, seasonal autoregressive integrated moving average; TabPFN, Tabular Prior-data Fitted Network; Theta, Theta method.

| **Pathology Domain** | **Model** | **RMSE (95% CI)** | **MAE (95% CI)** | **MAPE (%)** | **R<sup>2</sup>** |
|---|---|---|---|---|---|
| Ischaemic | Prophet | 48.82 (26.3–66.9) | 36.96 (18.6–54.7) | 8.2 | 0.25 |
|  | SARIMA | 45.46 (28.2–59.2) | 36.18 (21.8–50.3) | 8.4 | 0.35 |
|  | ARIMA | 74.17 (43.5–94.6) | 59.54 (30.7–86.9) | 13.2 | −0.74 |
|  | TabPFN | **38.63 (31.3–48.5)** | **31.75 (26.6–38.9)** | **7.9** | **0.53** |
|  | Linear | 107.60 (81.2–132.5) | 96.43 (71.0–125.5) | 21.8 | −2.65 |
|  | ETS | 41.87 (33.4–51.2) | 34.79 (26.2–42.4) | 8.5 | 0.45 |
|  | Theta | 60.78 (35.7–76.8) | 48.58 (28.1–65.7) | 11.0 | −0.17 |
|  | NB-GLM | 49.66 (31.1–65.7) | 39.01 (22.4–55.6) | 8.8 | 0.22 |
| Post-Treatment | Prophet | **31.78 (22.2–43.7)** | **24.77 (18.3–34.7)** | **6.7** | **0.38** |
|  | SARIMA | 48.13 (38.5–58.6) | 40.40 (31.9–51.3) | 11.6 | −0.42 |
|  | ARIMA | 41.61 (28.4–55.4) | 34.12 (23.5–47.5) | 9.1 | −0.06 |
|  | TabPFN | 74.95 (60.0–88.6) | 67.91 (54.9–83.1) | 19.2 | −2.44 |
|  | Linear | 73.12 (53.3–92.3) | 64.99 (48.8–84.1) | 17.1 | −2.28 |
|  | ETS | 48.25 (38.6–58.9) | 41.36 (32.5–51.4) | 11.9 | −0.43 |
|  | Theta | 43.72 (33.8–53.2) | 36.07 (27.6–45.4) | 10.1 | −0.17 |
|  | NB-GLM | 100.99 (80.3–121.9) | 91.49 (73.9–113.3) | 25.7 | −5.25 |
| Neoplastic / Paraneoplastic | Prophet | 35.13 (24.2–48.2) | **26.65 (18.2–40.0)** | **8.3** | 0.24 |
|  | SARIMA | **34.95 (25.7–46.6)** | 27.32 (20.6–38.8) | 8.7 | **0.25** |
|  | ARIMA | 41.71 (31.1–55.1) | 34.04 (25.5–46.1) | 10.9 | −0.07 |
|  | TabPFN | 51.32 (40.7–60.4) | 45.08 (35.1–54.7) | 15.5 | −0.62 |
|  | Linear | 50.79 (34.5–67.3) | 40.20 (26.0–58.5) | 12.1 | −0.59 |
|  | ETS | 50.25 (39.4–62.0) | 40.13 (31.3–52.0) | 13.8 | −0.55 |
|  | Theta | 42.31 (31.0–55.6) | 34.25 (25.4–48.6) | 10.8 | −0.10 |
|  | NB-GLM | 80.52 (66.7–93.8) | 72.73 (59.0–87.5) | 24.7 | −2.98 |
| Neurodegenerative / Dementia | Prophet | 43.78 (30.0–55.3) | 35.66 (23.9–48.9) | 13.0 | −0.68 |
|  | SARIMA | 48.10 (33.8–60.0) | 39.83 (26.1–55.3) | 14.5 | −1.03 |
|  | ARIMA | 60.06 (41.5–75.5) | 50.44 (32.1–69.4) | 18.4 | −2.16 |
|  | TabPFN | 64.38 (47.6–80.1) | 55.68 (37.1–74.9) | 20.5 | −2.63 |
|  | Linear | 55.32 (41.1–68.7) | 47.54 (33.4–63.3) | 17.5 | −1.68 |
|  | ETS | 42.73 (29.7–54.1) | 34.09 (22.4–46.9) | 12.5 | −0.60 |
|  | Theta | 45.34 (30.4–56.0) | 35.83 (22.2–49.7) | 13.0 | −0.80 |
|  | NB-GLM | **24.24 (18.9–30.3)** | **20.03 (16.4–26.3)** | **8.1** | **0.49** |
| Haemorrhagic | Prophet | **16.97 (13.7–20.2)** | **14.66 (11.3–18.4)** | **7.9** | **0.22** |
|  | SARIMA | 22.31 (17.5–26.8) | 19.54 (15.5–23.6) | 10.9 | −0.35 |
|  | ARIMA | 22.76 (16.5–28.8) | 17.85 (12.7–24.2) | 9.1 | −0.40 |
|  | TabPFN | 33.18 (27.8–38.0) | 29.06 (23.6–33.5) | 16.4 | −1.98 |
|  | Linear | 40.37 (34.7–47.2) | 36.58 (31.1–44.2) | 18.9 | −3.41 |
|  | ETS | 86.67 (68.6–103.6) | 80.54 (64.2–98.0) | 43.6 | −19.31 |
|  | Theta | 19.95 (16.6–23.4) | 17.14 (14.3–20.3) | 9.1 | −0.08 |
|  | NB-GLM | 41.37 (30.4–50.9) | 35.19 (25.2–45.3) | 19.4 | −3.63 |
| Inflammatory / Autoimmune | Prophet | 30.78 (23.2–39.4) | 26.64 (20.8–35.3) | 16.9 | −1.39 |
|  | SARIMA | 25.33 (17.0–34.4) | 19.46 (12.2–29.1) | 11.9 | −0.62 |
|  | ARIMA | 34.32 (22.4–46.1) | 28.16 (18.1–40.3) | 17.5 | −1.97 |
|  | TabPFN | 25.73 (16.6–35.2) | 19.89 (12.4–30.3) | 12.2 | −0.67 |
|  | Linear | 57.91 (48.7–69.0) | 55.02 (46.8–65.8) | 35.9 | −7.45 |
|  | ETS | **19.22 (13.0–25.1)** | **15.60 (11.0–21.7)** | **10.0** | **0.07** |
|  | Theta | 31.45 (21.0–41.4) | 26.14 (17.4–36.3) | 16.5 | −1.49 |
|  | NB-GLM | 36.51 (28.8–44.5) | 32.95 (26.4–40.9) | 21.3 | −2.36 |
| Congenital / Developmental | Prophet | **15.73 (10.6–20.5)** | **12.46 (8.9–17.2)** | **11.6** | **0.14** |
|  | SARIMA | 21.91 (17.0–27.6) | 17.57 (13.1–22.9) | 16.6 | −0.68 |
|  | ARIMA | 16.96 (11.8–20.7) | 13.23 (9.3–16.6) | 11.9 | 0.00 |
|  | TabPFN | 36.23 (29.3–44.4) | 32.16 (26.3–39.0) | 29.4 | −3.58 |
|  | Linear | 24.38 (19.5–28.2) | 20.98 (16.7–24.9) | 16.9 | −1.08 |
|  | ETS | 34.28 (28.3–42.2) | 30.53 (25.1–37.4) | 27.7 | −3.11 |
|  | Theta | 19.59 (13.1–24.4) | 15.76 (10.2–20.6) | 14.7 | −0.34 |
|  | NB-GLM | 30.08 (22.6–38.6) | 25.12 (19.1–32.8) | 23.3 | −2.16 |
| Vascular | Prophet | **14.71 (9.3–18.2)** | **11.12 (7.7–13.9)** | **9.7** | **0.03** |
|  | SARIMA | 20.51 (15.6–24.8) | 17.65 (12.9–22.2) | 14.1 | −0.88 |
|  | ARIMA | 28.25 (22.1–34.4) | 24.64 (18.9–31.7) | 19.5 | −2.57 |
|  | TabPFN | 19.37 (11.9–24.6) | 14.63 (9.9–19.0) | 13.5 | −0.68 |
|  | Linear | 26.20 (21.2–31.0) | 23.40 (18.6–28.6) | 18.7 | −2.07 |
|  | ETS | 24.05 (14.6–31.9) | 18.09 (11.5–24.7) | 16.7 | −1.59 |
|  | Theta | 15.74 (11.9–18.7) | 13.32 (9.3–16.7) | 11.0 | −0.11 |
|  | NB-GLM | 36.09 (24.4–45.1) | 30.06 (20.7–40.1) | 26.9 | −4.83 |
| Metabolic / Nutritional / Toxic | Prophet | **11.73 (8.7–14.4)** | **9.96 (6.8–13.0)** | **9.3** | **0.12** |
|  | SARIMA | 18.86 (14.1–23.7) | 15.44 (11.3–20.6) | 15.3 | −1.27 |
|  | ARIMA | 13.05 (10.1–15.8) | 10.85 (8.5–13.8) | 9.9 | −0.09 |
|  | TabPFN | 20.11 (15.5–24.0) | 16.69 (11.7–21.6) | 16.6 | −1.58 |
|  | Linear | 25.03 (20.0–29.8) | 22.06 (16.7–27.1) | 19.4 | −3.00 |
|  | ETS | 48.53 (38.0–59.5) | 44.47 (34.9–55.9) | 42.2 | −14.03 |
|  | Theta | 14.16 (11.9–16.7) | 11.69 (9.4–14.8) | 11.1 | −0.28 |
|  | NB-GLM | 28.34 (21.3–35.0) | 24.55 (18.1–31.3) | 23.8 | −4.13 |
| Infectious | Prophet | 8.02 (6.1–8.8) | 6.68 (4.8–7.6) | 19.9 | −0.19 |
|  | SARIMA | 6.94 (5.1–7.9) | **5.78 (4.0–6.8)** | 19.6 | 0.11 |
|  | ARIMA | 8.17 (5.9–9.3) | 6.42 (4.4–7.5) | 19.5 | −0.23 |
|  | TabPFN | 8.64 (6.4–9.8) | 6.80 (4.7–7.9) | 20.6 | −0.38 |
|  | Linear | 10.01 (7.6–11.1) | 8.46 (6.2–9.6) | 24.2 | −0.85 |
|  | ETS | 7.09 (5.3–7.8) | 5.89 (4.2–6.9) | **19.4** | 0.07 |
|  | Theta | 7.14 (5.3–8.1) | 6.03 (4.4–7.1) | 20.0 | 0.06 |
|  | NB-GLM | **6.64 (5.1–7.5)** | 5.79 (4.3–6.7) | 19.7 | **0.19** |
| Musculoskeletal | Prophet | 8.24 (6.5–9.9) | 6.94 (5.3–8.7) | 27.4 | −0.32 |
|  | SARIMA | 8.51 (6.8–10.3) | 7.29 (5.7–9.0) | 28.8 | −0.41 |
|  | ARIMA | 7.76 (6.1–8.7) | 6.39 (5.0–7.4) | 24.5 | −0.17 |
|  | TabPFN | 9.12 (7.1–11.5) | 7.56 (5.8–10.0) | 30.9 | −0.62 |
|  | Linear | **7.20 (5.4–8.3)** | **5.83 (4.2–7.0)** | **22.1** | **−0.01** |
|  | ETS | 9.33 (7.5–11.4) | 8.16 (6.6–10.3) | 32.8 | −0.69 |
|  | Theta | 8.45 (6.9–9.9) | 7.28 (5.8–8.7) | 28.6 | −0.39 |
|  | NB-GLM | 20.08 (16.7–24.8) | 18.39 (15.4–23.5) | 73.0 | −6.86 |
| CSF Disorders | Prophet | **6.11 (4.2–7.6)** | 4.98 (3.6–6.5) | 17.5 | **0.08** |
|  | SARIMA | 6.40 (4.7–7.8) | 5.14 (3.9–6.7) | 18.7 | −0.01 |
|  | ARIMA | 6.67 (4.5–8.7) | 5.15 (3.6–7.1) | **16.9** | −0.10 |
|  | TabPFN | 6.30 (4.8–7.7) | **4.83 (3.6–6.1)** | 18.0 | 0.02 |
|  | Linear | 8.19 (6.1–10.2) | 6.81 (5.3–8.7) | 20.7 | −0.66 |
|  | ETS | 6.69 (5.1–8.0) | 5.12 (3.9–6.3) | 19.6 | −0.10 |
|  | Theta | 6.48 (4.6–8.0) | 5.02 (3.5–6.7) | 17.4 | −0.04 |
|  | NB-GLM | 9.56 (7.6–11.6) | 8.07 (6.4–10.1) | 30.1 | −1.26 |
| Traumatic | Prophet | 3.99 (3.1–4.6) | 3.31 (2.4–3.9) | 14.5 | −0.08 |
|  | SARIMA | **3.64 (2.8–4.1)** | 3.12 (2.3–3.6) | 14.2 | **0.10** |
|  | ARIMA | 4.29 (3.4–4.7) | 3.75 (2.8–4.2) | 16.3 | −0.25 |
|  | TabPFN | 4.04 (3.2–4.5) | 3.56 (2.7–4.1) | 15.7 | −0.11 |
|  | Linear | 4.46 (3.6–5.1) | 3.82 (2.9–4.4) | 16.1 | −0.35 |
|  | ETS | 3.79 (3.0–4.3) | 3.18 (2.4–3.8) | 15.3 | 0.03 |
|  | Theta | 3.72 (2.9–4.1) | **3.04 (2.3–3.4)** | **13.5** | 0.06 |
|  | NB-GLM | 5.36 (4.2–6.8) | 4.44 (3.5–5.8) | 21.8 | −0.95 |
| Endocrine | Prophet | 4.63 (3.7–5.5) | 3.84 (2.8–4.8) | 25.4 | 0.03 |
|  | SARIMA | 4.89 (3.6–6.3) | 4.11 (3.1–5.4) | 28.7 | −0.08 |
|  | ARIMA | 4.72 (3.6–5.6) | 3.92 (2.9–4.8) | 25.3 | −0.01 |
|  | TabPFN | 4.90 (3.8–5.8) | 3.94 (2.9–4.8) | 24.5 | −0.09 |
|  | Linear | **4.48 (3.4–5.4)** | **3.66 (2.6–4.6)** | **24.1** | **0.09** |
|  | ETS | 4.63 (3.4–5.9) | 3.89 (2.8–5.0) | 26.9 | 0.03 |
|  | Theta | 4.63 (3.5–5.7) | 3.80 (2.7–4.9) | 26.4 | 0.03 |
|  | NB-GLM | 5.79 (4.0–7.8) | 4.82 (3.5–6.7) | 35.5 | −0.51 |
| Cerebrovascular | Prophet | 6.02 (4.8–7.4) | 4.75 (3.7–6.1) | 21.5 | −0.51 |
|  | SARIMA | 5.15 (3.9–6.5) | 3.84 (2.7–5.3) | 18.0 | −0.10 |
|  | ARIMA | 6.73 (5.3–8.3) | 5.54 (4.3–7.0) | 25.6 | −0.88 |
|  | TabPFN | 6.26 (5.0–7.4) | 5.28 (4.0–6.6) | 30.1 | −0.63 |
|  | Linear | 8.49 (7.1–10.2) | 7.42 (6.3–9.1) | 33.5 | −1.99 |
|  | ETS | 5.53 (4.2–6.9) | 4.30 (3.0–5.6) | 20.7 | −0.27 |
|  | Theta | 5.19 (3.8–6.6) | 3.93 (2.7–5.3) | 19.4 | −0.12 |
|  | NB-GLM | **4.22 (3.0–5.7)** | **3.22 (2.2–4.6)** | **16.5** | **0.26** |
| Ophthalmological | Prophet | 3.46 (3.0–4.0) | 2.99 (2.6–3.5) | 51.0 | −0.15 |
|  | SARIMA | 3.95 (3.5–4.6) | 3.40 (3.0–3.9) | 60.4 | −0.50 |
|  | ARIMA | 3.28 (2.7–3.9) | **2.76 (2.3–3.3)** | **44.7** | −0.04 |
|  | TabPFN | 3.80 (3.1–4.6) | 3.14 (2.4–3.9) | 47.3 | −0.39 |
|  | Linear | **3.22 (2.8–3.7)** | 2.79 (2.4–3.2) | 47.5 | **0.00** |
|  | ETS | 3.46 (2.9–4.0) | 2.98 (2.6–3.5) | 50.6 | −0.16 |
|  | Theta | 3.47 (2.9–4.1) | 2.98 (2.6–3.5) | 50.7 | −0.17 |
|  | NB-GLM | 4.17 (3.3–5.2) | 3.53 (2.9–4.6) | 74.4 | −0.68 |

**Table S4.** The composite benchmark compared with each fitted model. The composite is compared against each individually fitted model over the test period, with the difference in mean RMSE, its two-way cluster bootstrap 95% confidence interval, and the P value. The interval and the two-sided P value come from the same resamples (domains resampled with replacement and months in aligned blocks of three; 1,000,000 resamples). Negative values favour the composite. Abbreviations: ARIMA, autoregressive integrated moving average; CI, confidence interval; ETS, exponential smoothing; Linear, linear regression; NB-GLM, negative binomial generalised linear model; RMSE, root mean squared error; SARIMA, seasonal autoregressive integrated moving average; TabPFN, Tabular Prior-data Fitted Network; Theta, Theta method.

| **Model** | **Composite − model** | **95% CI** | **P** |
|---|---|---|---|
| Prophet | −0.75 | −2.39 to 0.70 | 0.38 |
| SARIMA | −2.94 | −6.51 to −0.01 | 0.049 |
| ARIMA | −6.03 | −11.74 to −1.38 | 0.0032 |
| TabPFN | −8.06 | −15.94 to −1.24 | 0.018 |
| Linear | −14.30 | −24.47 to −6.17 | <0.0001 |
| ETS | −9.90 | −21.16 to −1.11 | 0.022 |
| Theta | −3.38 | −6.20 to −0.61 | 0.011 |
| NB-GLM | −12.85 | −24.74 to −3.83 | 0.0018 |

**Table S5.**
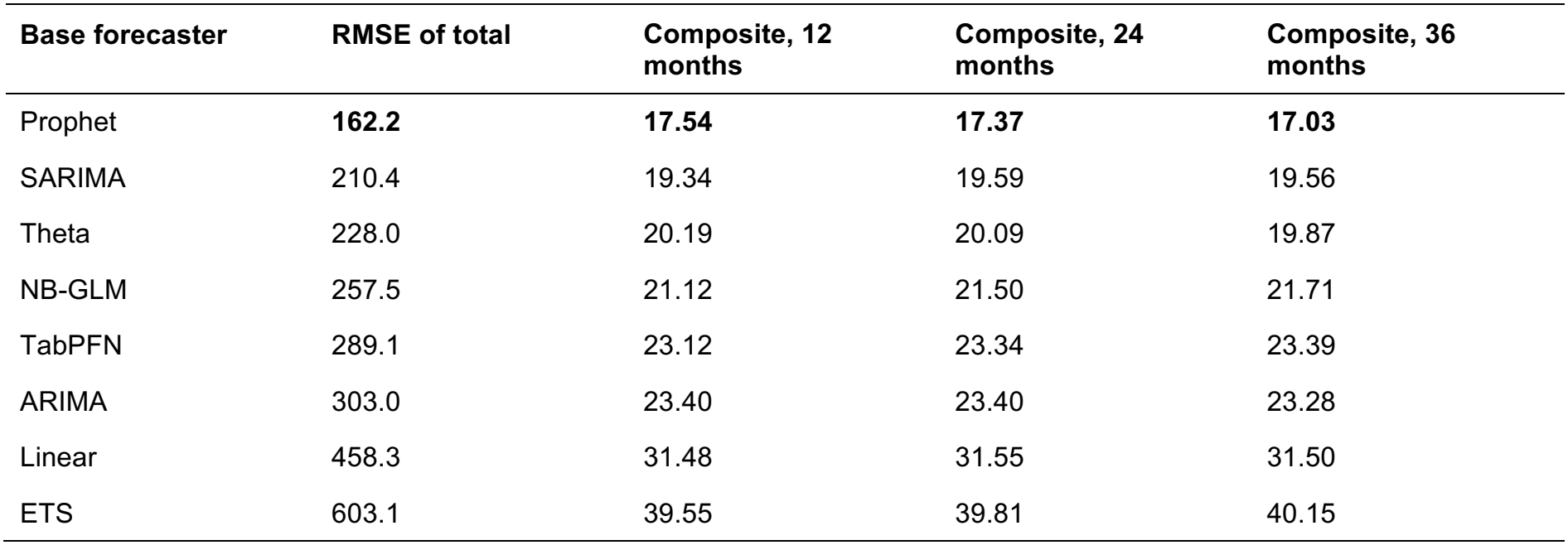
Composite accuracy by base forecaster and share window. Composite accuracy (mean RMSE across sixteen domains) by the base forecaster used for the total and by the window over which the fixed shares were estimated. RMSE of total is the test-period RMSE of each base forecaster’s forecast of the monthly total of domain assignments. Each model’s mean RMSE when fitted to each domain is in main-text Table 2. The lowest value in each column is shown in bold. Abbreviations: ARIMA, autoregressive integrated moving average; ETS, exponential smoothing; Linear, linear regression; NB-GLM, negative binomial generalised linear model; RMSE, root mean squared error; SARIMA, seasonal autoregressive integrated moving average; TabPFN, Tabular Prior-data Fitted Network; Theta, Theta method.

**Table S6.** Model performance across the five forecast origins. The models were refitted at five forecast origins (December 2008, 2010, 2012, 2014 and 2016), each forecasting the next 24 months. For each model, the table gives the number of the 80 domain–origin combinations (sixteen domains at five origins) in which it had the lowest RMSE, its mean rank and its mean RMSE. The upper three rows rank the eight fitted models; the lower three rank them again with the composite benchmark included. At the December 2016 origin, TabPFN was refitted with its own random seed, so its values differ slightly from those in the main-text Table 2 (mean RMSE 26.01 against 25.44). The best value in each row is shown in bold. Abbreviations: ARIMA, autoregressive integrated moving average; ETS, exponential smoothing; Linear, linear regression; NB-GLM, negative binomial generalised linear model; RMSE, root mean squared error; SARIMA, seasonal autoregressive integrated moving average; TabPFN, Tabular Prior-data Fitted Network; Theta, Theta method.

|  | **Prophet** | **SARIMA** | **ARIMA** | **TabPFN** | **Linear** | **ETS** | **Theta** | **NB-GLM** | **Composite** |
|---|---|---|---|---|---|---|---|---|---|
| Wins (of 80) | 19 | 6 | 1 | 4 | 10 | 16 | 4 | **20** | – |
| Mean rank | **3.11** | 4.01 | 6.03 | 5.38 | 5.06 | 3.83 | 4.25 | 4.34 | – |
| Mean RMSE | **13.83** | 15.20 | 19.98 | 17.94 | 20.82 | 16.87 | 17.05 | 17.67 | – |
| Wins, with composite | 8 | 4 | 1 | 4 | 6 | 13 | 3 | 16 | **25** |
| Mean rank, with composite | 3.79 | 4.71 | 6.85 | 6.20 | 5.90 | 4.49 | 5.04 | 5.01 | **3.01** |
| Mean RMSE, with composite | 13.83 | 15.20 | 19.98 | 17.94 | 20.82 | 16.87 | 17.05 | 17.67 | **13.27** |

**Table S7.** The composite benchmark at each forecast origin. Each row is one 24-month test window, and values are mean RMSE across the sixteen domains. Composite: the composite benchmark. Prophet: Prophet fitted to each domain. Chosen in advance: for each domain, the fitted model with the lowest mean RMSE at the earlier origins (so none at the first origin). Best fitted (hindsight): the model that turned out best in each domain, known only after the window and shown merely as a reference that could not be achieved in practice. The last two columns count the domains in which the composite was more accurate than Prophet and than every fitted model. Choosing in advance by mean rank, by how often a model was best, or by the most recent origin alone led to the same conclusion. The best fitted model at the December 2016 origin used the back-test’s own TabPFN run (see Table S6). Abbreviations: RMSE, root mean squared error; TabPFN, Tabular Prior-data Fitted Network.

| **Test window** | **Composite** | **Prophet** | **Chosen in advance** | **Best fitted (hindsight)** | **Composite beats Prophet (of 16)** | **Composite beats all fitted (of 16)** |
|---|---|---|---|---|---|---|
| 2009–2010 | 10.36 | 11.10 | – | 8.91 | 13 | 4 |
| 2011–2012 | 9.27 | 9.73 | 10.21 | 8.48 | 9 | 6 |
| 2013–2014 | 10.92 | 11.76 | 13.49 | 10.37 | 11 | 7 |
| 2015–2016 | 18.44 | 18.45 | 20.49 | 15.11 | 10 | 2 |
| 2017–2018 | 17.37 | 18.12 | 20.26 | 15.28 | 11 | 6 |

**Table S8.**
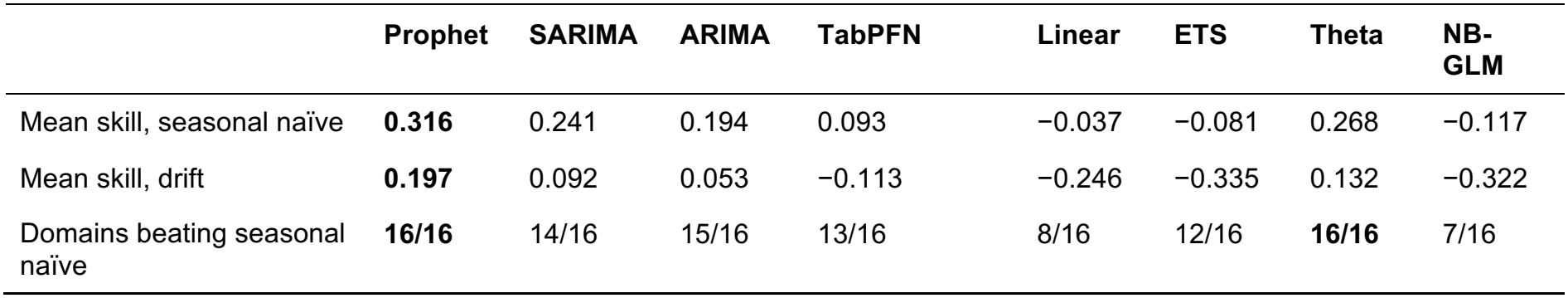
Model performance against naïve benchmarks. Mean skill scores against the two naïve benchmarks over the held-out test period. Skill is 1 − (RMSE model / RMSE benchmark); positive values indicate improvement, and a model counts as beating the seasonal naïve benchmark in a domain when its skill against it is positive. The best value in each row is shown in bold. Abbreviations: ARIMA, autoregressive integrated moving average; ETS, exponential smoothing; Linear, linear regression; NB-GLM, negative binomial generalised linear model; RMSE, root mean squared error; SARIMA, seasonal autoregressive integrated moving average; TabPFN, Tabular Prior-data Fitted Network; Theta, Theta method.

|  | **Prophet** | **SARIMA** | **ARIMA** | **TabPFN** | **Linear** | **ETS** | **Theta** | **NB-GLM** |
|---|---|---|---|---|---|---|---|---|
| Mean skill, seasonal naïve | **0.316** | 0.241 | 0.194 | 0.093 | −0.037 | −0.081 | 0.268 | −0.117 |
| Mean skill, drift | **0.197** | 0.092 | 0.053 | −0.113 | −0.246 | −0.335 | 0.132 | −0.322 |
| Domains beating seasonal naïve | **16/16** | 14/16 | 15/16 | 13/16 | 8/16 | 12/16 | **16/16** | 7/16 |

**Table S9.**
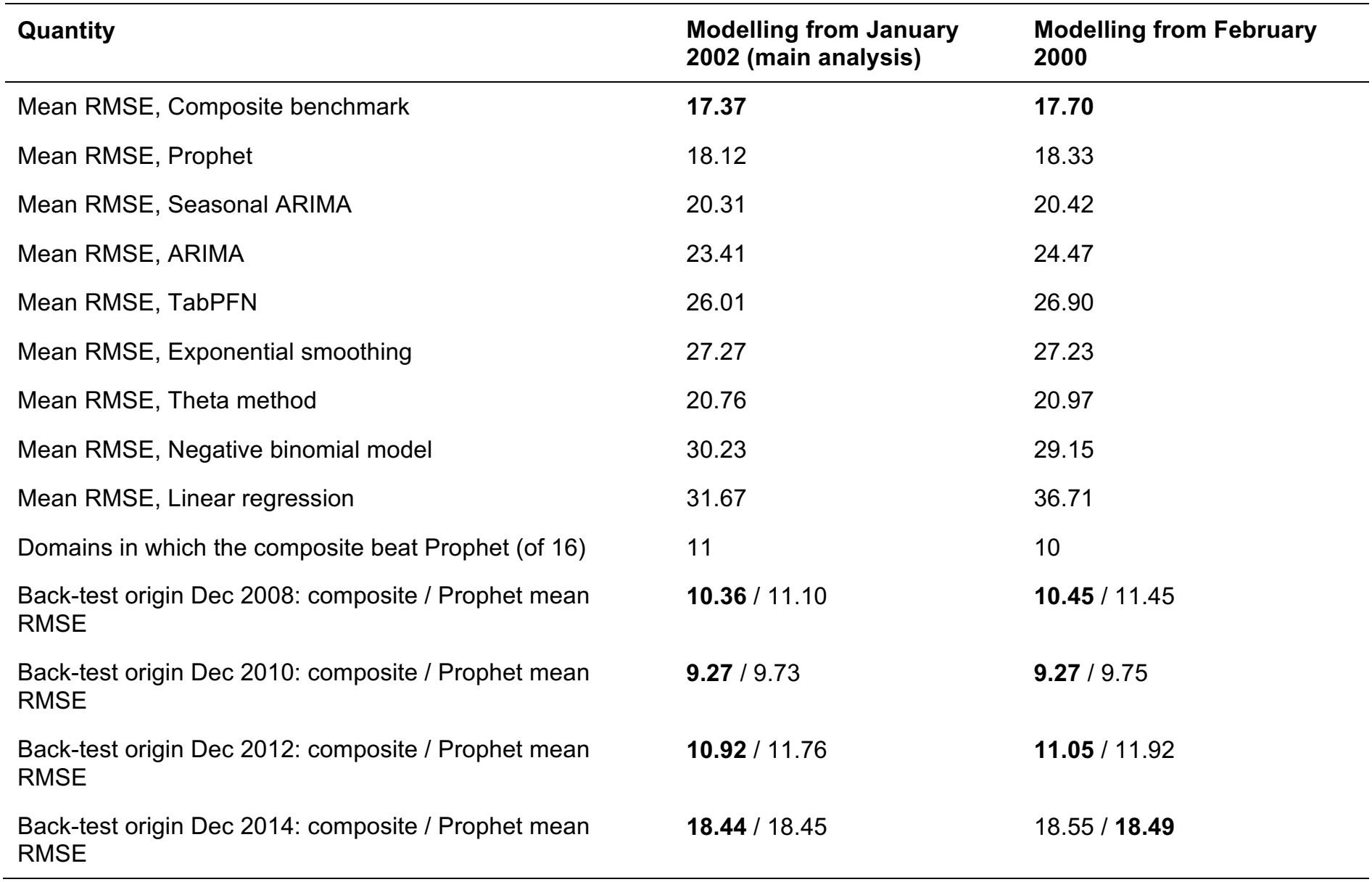
Sensitivity of the main comparison to the modelling start date. All eight models and the composite benchmark were refitted with the training window opening in February 2000 instead of January 2002, at every origin. In the January 2002 column, TabPFN’s value came from the back-test’s own run at the December 2016 origin (Table S6), so it differed from main-text Table 2. The lowest mean RMSE in each column and the lower value of each pair are shown in bold. Abbreviations: ARIMA, autoregressive integrated moving average; RMSE, root mean squared error; TabPFN, Tabular Prior-data Fitted Network.

| **Quantity** | **Modelling from January 2002 (main analysis)** | **Modelling from February 2000** |
|---|---|---|
| Mean RMSE, Composite benchmark | **17.37** | **17.70** |
| Mean RMSE, Prophet | 18.12 | 18.33 |
| Mean RMSE, Seasonal ARIMA | 20.31 | 20.42 |
| Mean RMSE, ARIMA | 23.41 | 24.47 |
| Mean RMSE, TabPFN | 26.01 | 26.90 |
| Mean RMSE, Exponential smoothing | 27.27 | 27.23 |
| Mean RMSE, Theta method | 20.76 | 20.97 |
| Mean RMSE, Negative binomial model | 30.23 | 29.15 |
| Mean RMSE, Linear regression | 31.67 | 36.71 |
| Domains in which the composite beat Prophet (of 16) | 11 | 10 |
| Back-test origin Dec 2008: composite / Prophet mean RMSE | **10.36** / 11.10 | **10.45** / 11.45 |
| Back-test origin Dec 2010: composite / Prophet mean RMSE | **9.27** / 9.73 | **9.27** / 9.75 |
| Back-test origin Dec 2012: composite / Prophet mean RMSE | **10.92** / 11.76 | **11.05** / 11.92 |
| Back-test origin Dec 2014: composite / Prophet mean RMSE | **18.44** / 18.45 | 18.55 / **18.49** |

**Table S10.**
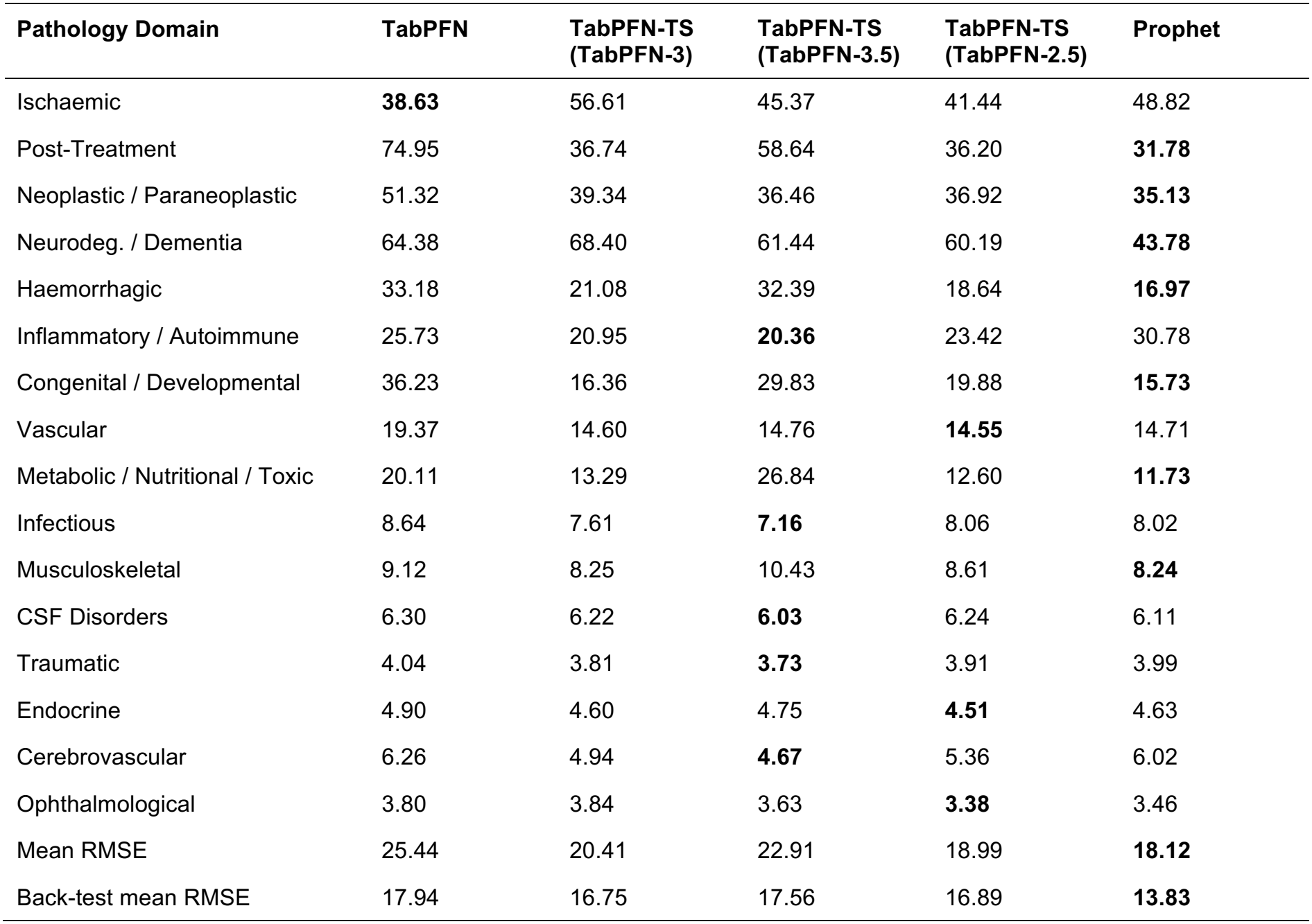
TabPFN-TS compared with our TabPFN implementation. Test-period RMSE (January 2017 to December 2018) of TabPFN-TS run locally with three versions of the TabPFN weights, with our TabPFN implementation (main-text Table 2; TabPFN-3 weights) and Prophet for comparison. Mean RMSE is across the sixteen domains; back-test mean RMSE is across the 80 domain–origin combinations of Table S6. The lowest RMSE in each row is shown in bold. Abbreviations: CSF, cerebrospinal fluid; Neurodeg., neurodegenerative; RMSE, root mean squared error; TabPFN, Tabular Prior-data Fitted Network; TabPFN-TS, TabPFN for time series.

| **Pathology Domain** | **TabPFN** | **TabPFN-TS (TabPFN-3)** | **TabPFN-TS (TabPFN-3.5)** | **TabPFN-TS (TabPFN-2.5)** | **Prophet** |
|---|---|---|---|---|---|
| Ischaemic | **38.63** | 56.61 | 45.37 | 41.44 | 48.82 |
| Post-Treatment | 74.95 | 36.74 | 58.64 | 36.20 | **31.78** |
| Neoplastic / Paraneoplastic | 51.32 | 39.34 | 36.46 | 36.92 | **35.13** |
| Neurodeg. / Dementia | 64.38 | 68.40 | 61.44 | 60.19 | **43.78** |
| Haemorrhagic | 33.18 | 21.08 | 32.39 | 18.64 | **16.97** |
| Inflammatory / Autoimmune | 25.73 | 20.95 | **20.36** | 23.42 | 30.78 |
| Congenital / Developmental | 36.23 | 16.36 | 29.83 | 19.88 | **15.73** |
| Vascular | 19.37 | 14.60 | 14.76 | **14.55** | 14.71 |
| Metabolic / Nutritional / Toxic | 20.11 | 13.29 | 26.84 | 12.60 | **11.73** |
| Infectious | 8.64 | 7.61 | **7.16** | 8.06 | 8.02 |
| Musculoskeletal | 9.12 | 8.25 | 10.43 | 8.61 | **8.24** |
| CSF Disorders | 6.30 | 6.22 | **6.03** | 6.24 | 6.11 |
| Traumatic | 4.04 | 3.81 | **3.73** | 3.91 | 3.99 |
| Endocrine | 4.90 | 4.60 | 4.75 | **4.51** | 4.63 |
| Cerebrovascular | 6.26 | 4.94 | **4.67** | 5.36 | 6.02 |
| Ophthalmological | 3.80 | 3.84 | 3.63 | **3.38** | 3.46 |
| Mean RMSE | 25.44 | 20.41 | 22.91 | 18.99 | **18.12** |
| Back-test mean RMSE | 17.94 | 16.75 | 17.56 | 16.89 | **13.83** |

**Table S11.**
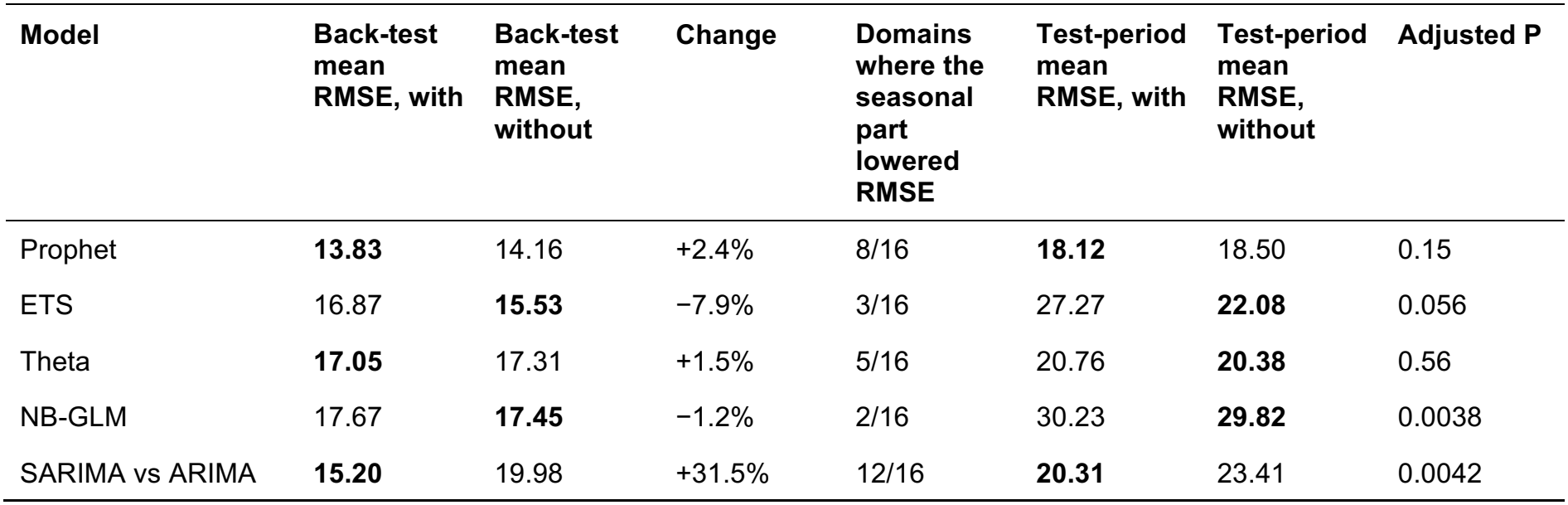
Seasonal components switched off. Mean RMSE with and without each model’s seasonal component over the 80 domain–origin combinations of the back-test (Table S6) and over the test period (the December 2016 origin), the change in back-test mean RMSE when it was switched off, and the number of domains in which the seasonal component lowered the domain’s mean RMSE across the five origins. P values are from Wilcoxon signed-rank tests over the sixteen domains, Benjamini–Hochberg-adjusted across the five rows. The lower value of each pair is shown in bold. Abbreviations: ARIMA, autoregressive integrated moving average; ETS, exponential smoothing; NB-GLM, negative binomial generalised linear model; RMSE, root mean squared error; SARIMA, seasonal autoregressive integrated moving average; Theta, Theta method.

| **Model** | **Back-test mean RMSE, with** | **Back-test mean RMSE, without** | **Change** | **Domains where the seasonal part lowered RMSE** | **Test-period mean RMSE, with** | **Test-period mean RMSE, without** | **Adjusted P** |
|---|---|---|---|---|---|---|---|
| Prophet | **13.83** | 14.16 | +2.4% | 8/16 | **18.12** | 18.50 | 0.15 |
| ETS | 16.87 | **15.53** | −7.9% | 3/16 | 27.27 | **22.08** | 0.056 |
| Theta | **17.05** | 17.31 | +1.5% | 5/16 | 20.76 | **20.38** | 0.56 |
| NB-GLM | 17.67 | **17.45** | −1.2% | 2/16 | 30.23 | **29.82** | 0.0038 |
| SARIMA vs ARIMA | **15.20** | 19.98 | +31.5% | 12/16 | **20.31** | 23.41 | 0.0042 |

**Table S12.** Pathology domains named per study. Studies between January 2000 and December 2018 by the number of the sixteen pathology domains that their report asserted, with the percentage of studies in the first and last calendar years.

| **Pathology domains named** | **Studies** | **% of studies** | **% in 2000** | **% in 2018** |
|---|---|---|---|---|
| None | 89,577 | 42.1 | 48.9 | 39.2 |
| One | 66,919 | 31.4 | 33.8 | 30.8 |
| Two | 37,528 | 17.6 | 13.4 | 19.0 |
| Three or more | 18,782 | 8.8 | 3.9 | 11.1 |
| All studies | 212,806 | 100.0 | 100.0 | 100.0 |

## Supplementary Figures

**Figure S1.**
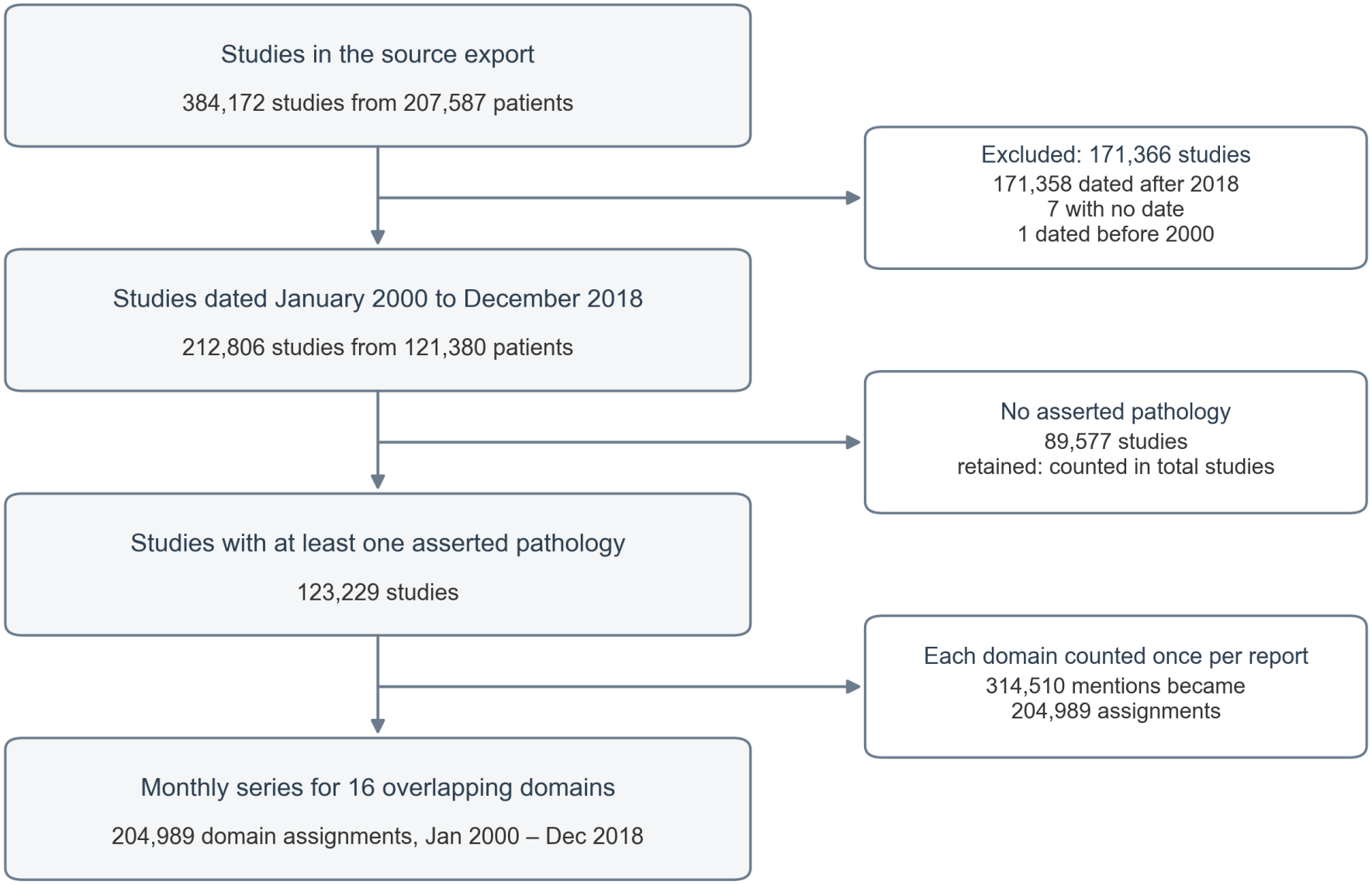
Derivation of the study cohort. An asserted pathology is one that the report states is present. The main modelling, growth and change-in-share analyses used January 2002 to December 2018 (204,086 studies; 198,739 domain assignments).

**Figure S2.**
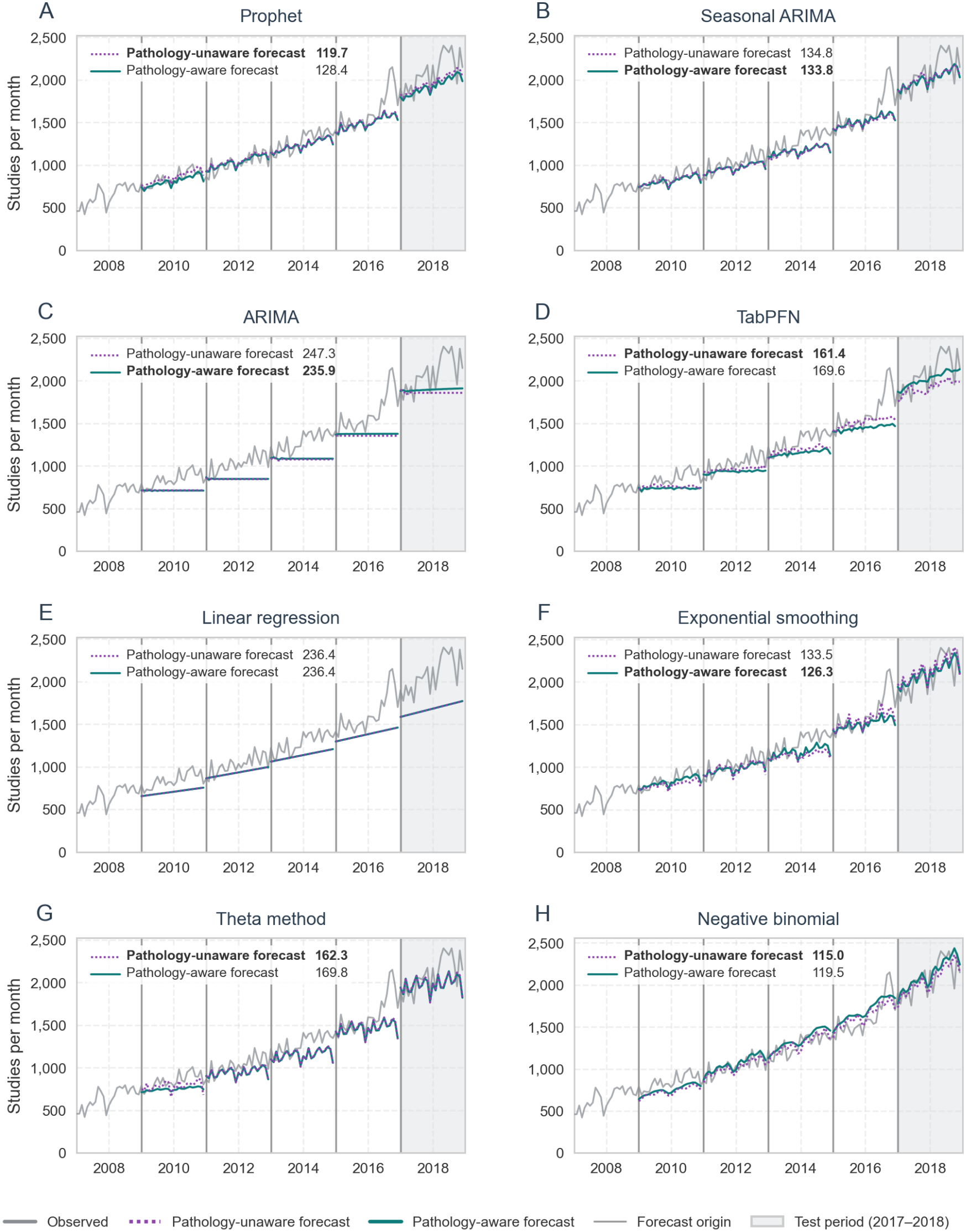
Pathology-unaware and pathology-aware forecasts of total monthly studies. Observed monthly studies are grey. Each panel shows one model’s forecasts 24 months ahead from each of the five forecast origins (vertical lines; December 2008, 2010, 2012, 2014 and 2016): the pathology-unaware forecast, from the model fitted to the total (dotted purple), and the pathology-aware forecast, summed from the model’s forecasts for the sixteen domains and for studies naming none, with each study counted once (solid teal). The box in each panel gives the RMSE of each forecast averaged over the five origins (Table S2), with the lower in bold. Abbreviations: ARIMA, autoregressive integrated moving average; RMSE, root mean squared error; TabPFN, Tabular Prior-data Fitted Network.

**Figure S3.**
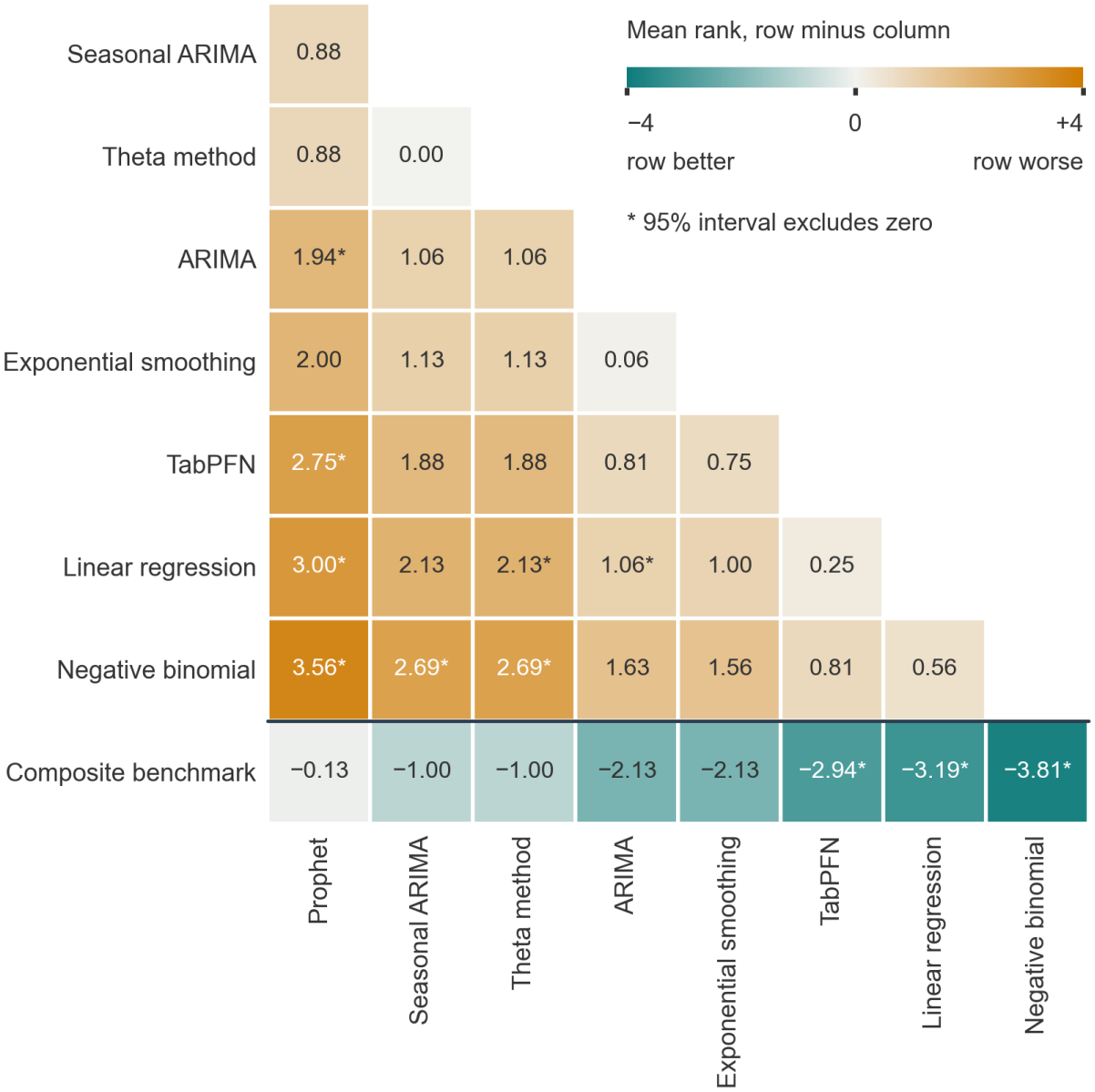
Pairwise differences in mean rank over the test period. Each cell is the mean rank of the row model minus that of the column model; negative differences favour the row model. Ranks are among the eight fitted models, or among nine for pairs involving the composite. An asterisk marks a pair whose two-way cluster bootstrap 95% confidence interval excludes zero (100,000 resamples; domains resampled with replacement, months in aligned blocks of three). Abbreviations: ARIMA, autoregressive integrated moving average; TabPFN, Tabular Prior-data Fitted Network.

---

The RECORD statement – checklist of items, extended from the STROBE statement, that should be reported in observational studies using routinely collected health data.

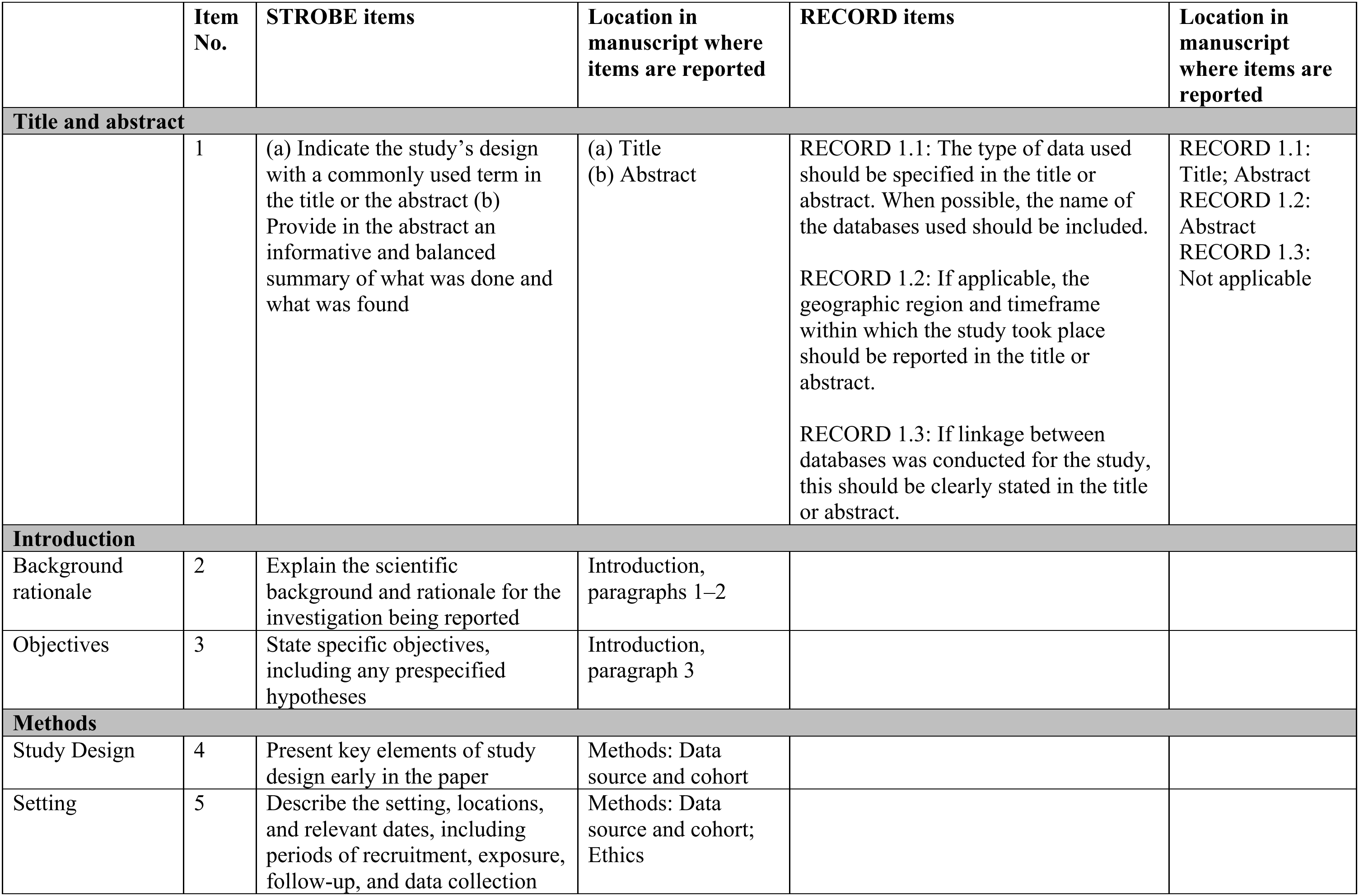
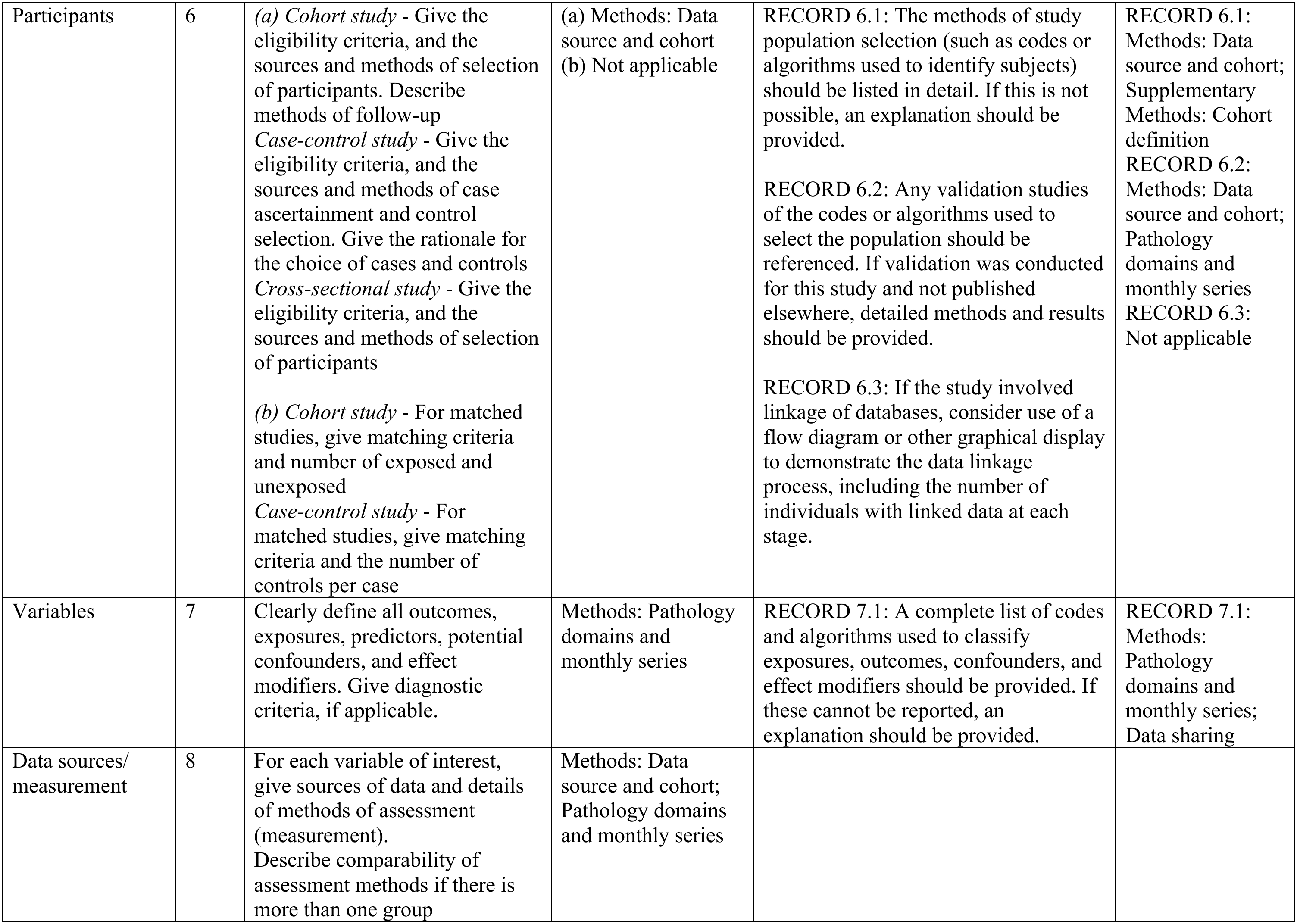
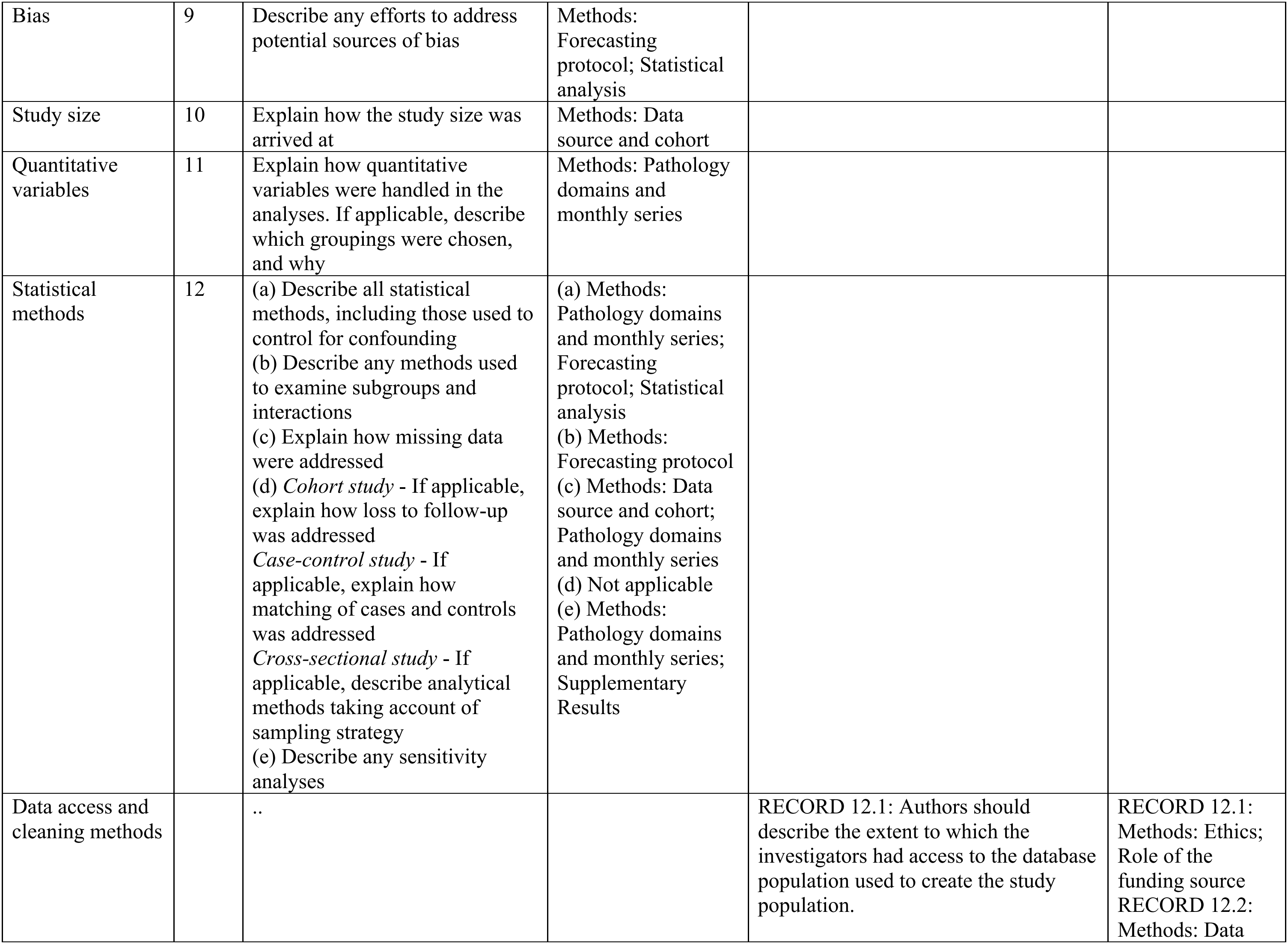
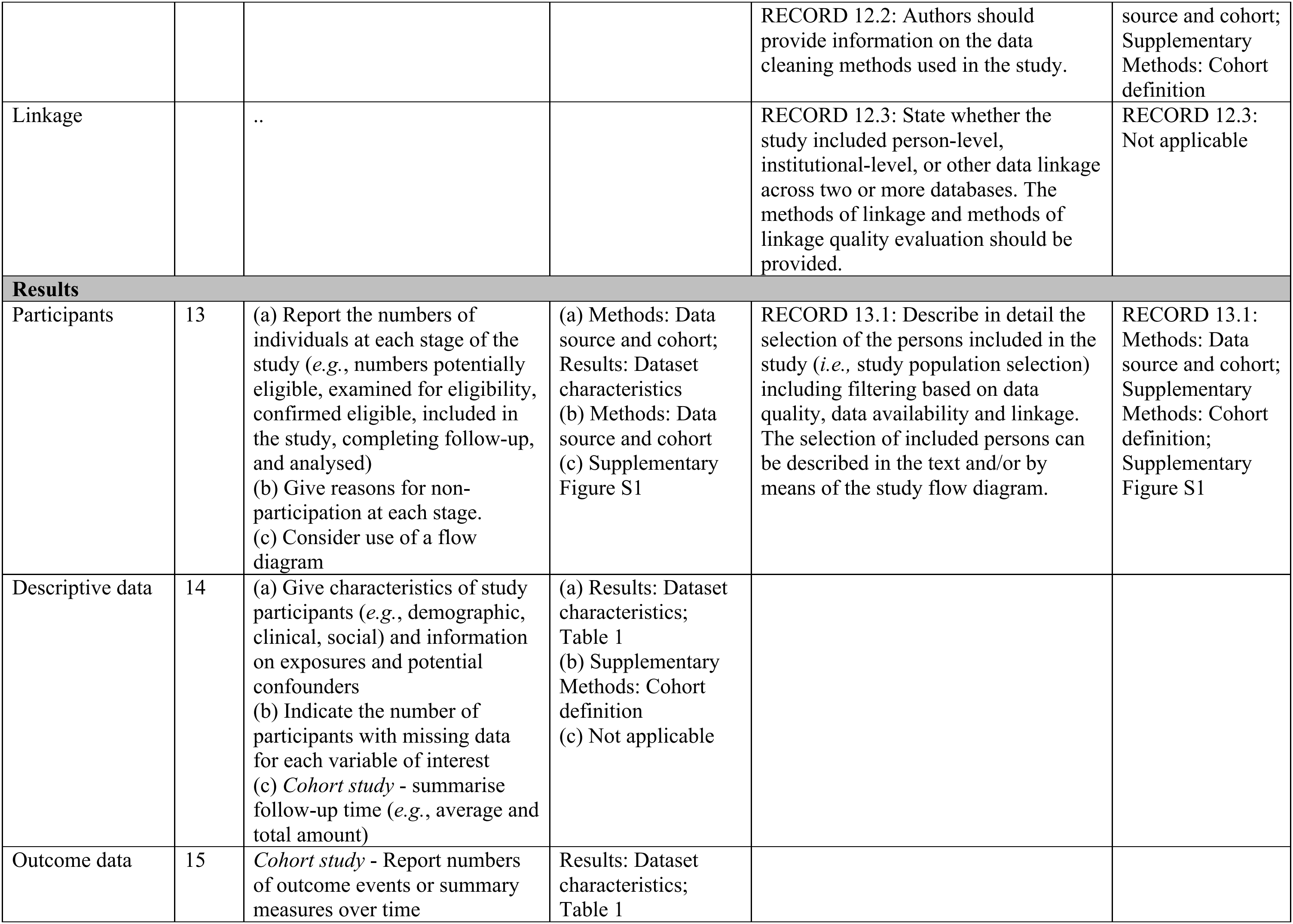
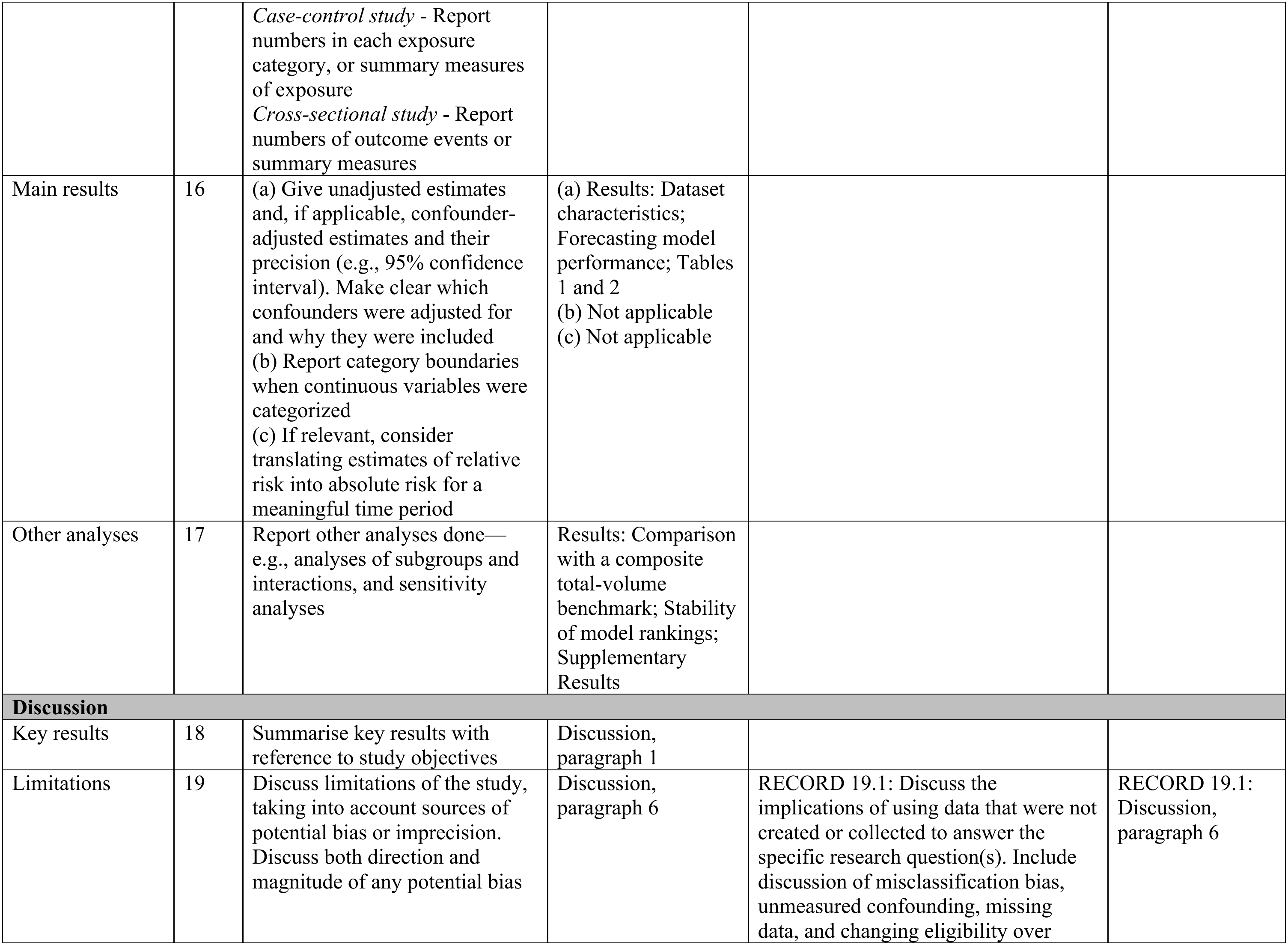
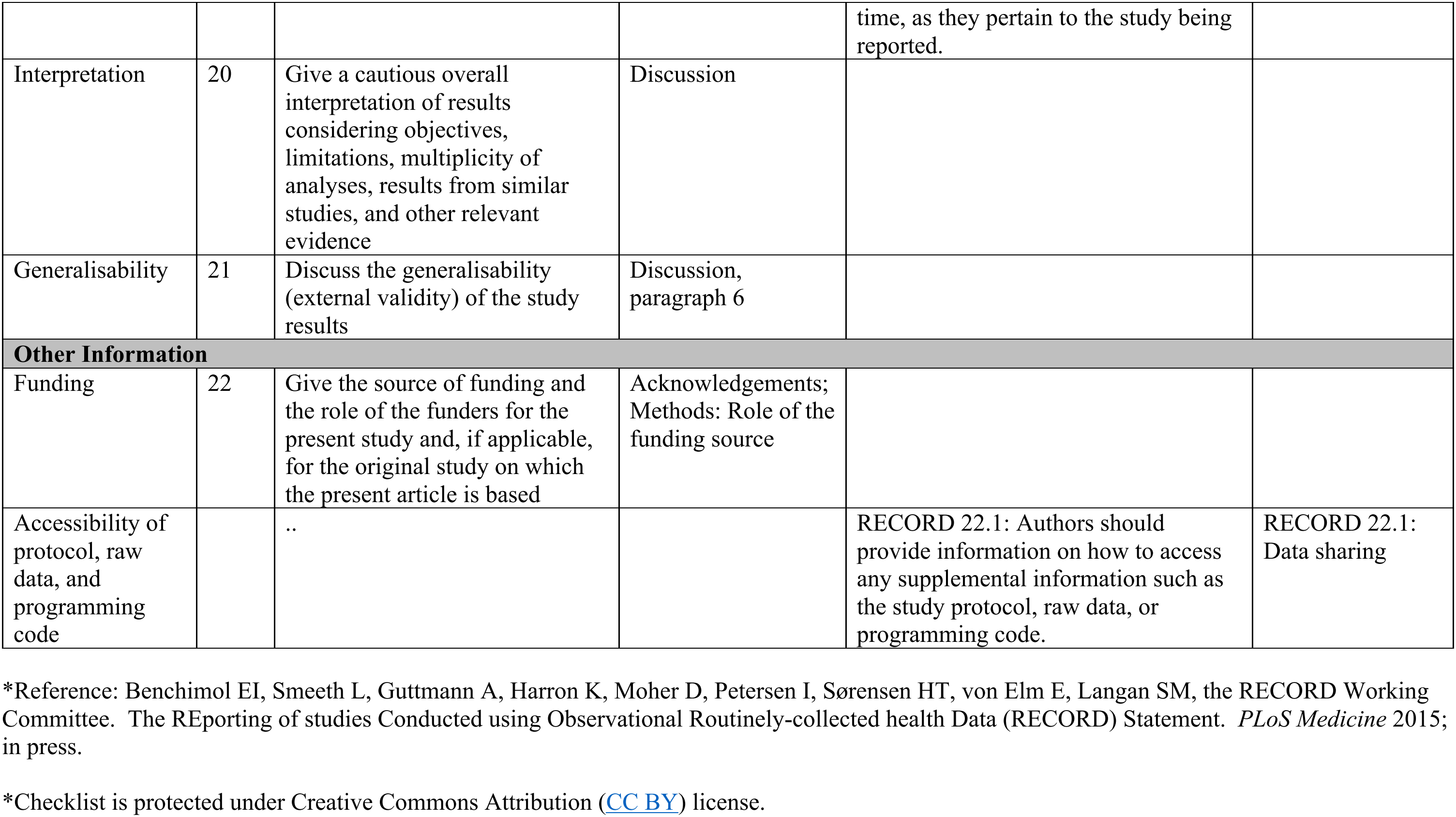

|  | **Item No.** | **STROBE items** | **Location in manuscript where items are reported** | **RECORD items** | **Location in manuscript where items are reported** |
|---|---|---|---|---|---|
| **Title and abstract** |  |  |  |  |  |
|  | 1 | (a) Indicate the study’s design with a commonly used term in the title or the abstract (b) Provide in the abstract an informative and balanced summary of what was done and what was found | (a) Title<br>(b) Abstract | RECORD 1.1: The type of data used should be specified in the title or abstract. When possible, the name of the databases used should be included.<br>RECORD 1.2: If applicable, the geographic region and timeframe within which the study took place should be reported in the title or abstract.<br>RECORD 1.3: If linkage between databases was conducted for the study, this should be clearly stated in the title or abstract. | RECORD 1.1: Title; Abstract<br>RECORD 1.2: Abstract<br>RECORD 1.3: Not applicable |
| **Introduction** |  |  |  |  |  |
| Background rationale | 2 | Explain the scientific background and rationale for the investigation being reported | Introduction, paragraphs 1–2 |  |  |
| Objectives | 3 | State specific objectives, including any prespecified hypotheses | Introduction, paragraph 3 |  |  |
| **Methods** |  |  |  |  |  |
| Study Design | 4 | Present key elements of study design early in the paper | Methods: Data source and cohort |  |  |
| Setting | 5 | Describe the setting, locations, and relevant dates, including periods of recruitment, exposure, follow-up, and data collection | Methods: Data source and cohort; Ethics |  |  |
| Participants | 6 | *(a) Cohort study* - Give the eligibility criteria, and the sources and methods of selection of participants. Describe methods of follow-up<br>*Case-control study* - Give the eligibility criteria, and the sources and methods of case ascertainment and control selection. Give the rationale for the choice of cases and controls<br>*Cross-sectional study* - Give the eligibility criteria, and the sources and methods of selection of participants<br>*(b) Cohort study* - For matched studies, give matching criteria and number of exposed and unexposed<br>*Case-control study* - For matched studies, give matching criteria and the number of controls per case | (a) Methods: Data source and cohort<br>(b) Not applicable | RECORD 6.1: The methods of study population selection (such as codes or algorithms used to identify subjects) should be listed in detail. If this is not possible, an explanation should be provided.<br>RECORD 6.2: Any validation studies of the codes or algorithms used to select the population should be referenced. If validation was conducted for this study and not published elsewhere, detailed methods and results should be provided.<br>RECORD 6.3: If the study involved linkage of databases, consider use of a flow diagram or other graphical display to demonstrate the data linkage process, including the number of individuals with linked data at each stage. | RECORD 6.1: Methods: Data source and cohort; Supplementary Methods: Cohort definition<br>RECORD 6.2: Methods: Data source and cohort; Pathology domains and monthly series<br>RECORD 6.3: Not applicable |
| Variables | 7 | Clearly define all outcomes, exposures, predictors, potential confounders, and effect modifiers. Give diagnostic criteria, if applicable. | Methods: Pathology domains and monthly series | RECORD 7.1: A complete list of codes and algorithms used to classify exposures, outcomes, confounders, and effect modifiers should be provided. If these cannot be reported, an explanation should be provided. | RECORD 7.1: Methods: Pathology domains and monthly series; Data sharing |
| Data sources/ measurement | 8 | For each variable of interest, give sources of data and details of methods of assessment (measurement).<br>Describe comparability of assessment methods if there is more than one group | Methods: Data source and cohort; Pathology domains and monthly series |  |  |
| Bias | 9 | Describe any efforts to address potential sources of bias | Methods: Forecasting protocol; Statistical analysis |  |  |
| Study size | 10 | Explain how the study size was arrived at | Methods: Data source and cohort |  |  |
| Quantitative variables | 11 | Explain how quantitative variables were handled in the analyses. If applicable, describe which groupings were chosen, and why | Methods: Pathology domains and monthly series |  |  |
| Statistical methods | 12 | (a) Describe all statistical methods, including those used to control for confounding<br>(b) Describe any methods used to examine subgroups and interactions<br>(c) Explain how missing data were addressed<br>(d) *Cohort study* - If applicable, explain how loss to follow-up was addressed<br>*Case-control study* - If applicable, explain how matching of cases and controls was addressed<br>*Cross-sectional study* - If applicable, describe analytical methods taking account of sampling strategy<br>(e) Describe any sensitivity analyses | (a) Methods: Pathology domains and monthly series; Forecasting protocol; Statistical analysis<br>(b) Methods: Forecasting protocol<br>(c) Methods: Data source and cohort; Pathology domains and monthly series<br>(d) Not applicable<br>(e) Methods: Pathology domains and monthly series; Supplementary Results |  |  |
| Data access and cleaning methods |  | .. |  | RECORD 12.1: Authors should describe the extent to which the investigators had access to the database population used to create the study population.<br>RECORD 12.2: Authors should provide information on the data cleaning methods used in the study. | RECORD 12.1: Methods: Ethics; Role of the funding source<br>RECORD 12.2: Methods: Data source and cohort; Supplementary Methods: Cohort definition |
| Linkage |  | .. |  | RECORD 12.3: State whether the study included person-level, institutional-level, or other data linkage across two or more databases. The methods of linkage and methods of linkage quality evaluation should be provided. | RECORD 12.3: Not applicable |
| **Results** |  |  |  |  |  |
| Participants | 13 | (a) Report the numbers of individuals at each stage of the study (*e.g.*, numbers potentially eligible, examined for eligibility, confirmed eligible, included in the study, completing follow-up, and analysed)<br>(b) Give reasons for non-participation at each stage.<br>(c) Consider use of a flow diagram | (a) Methods: Data source and cohort; Results: Dataset characteristics<br>(b) Methods: Data source and cohort<br>(c) Supplementary Figure S1 | RECORD 13.1: Describe in detail the selection of the persons included in the study (*i.e.,* study population selection) including filtering based on data quality, data availability and linkage. The selection of included persons can be described in the text and/or by means of the study flow diagram. | RECORD 13.1: Methods: Data source and cohort; Supplementary Methods: Cohort definition; Supplementary Figure S1 |
| Descriptive data | 14 | (a) Give characteristics of study participants (*e.g.*, demographic, clinical, social) and information on exposures and potential confounders<br>(b) Indicate the number of participants with missing data for each variable of interest<br>(c) *Cohort study* - summarise follow-up time (*e.g.*, average and total amount) | (a) Results: Dataset characteristics; Table 1<br>(b) Supplementary Methods: Cohort definition<br>(c) Not applicable |  |  |
| Outcome data | 15 | *Cohort study* - Report numbers of outcome events or summary measures over time<br>*Case-control study* - Report numbers in each exposure category, or summary measures of exposure<br>*Cross-sectional study* - Report numbers of outcome events or summary measures | Results: Dataset characteristics; Table 1 |  |  |
| Main results | 16 | (a) Give unadjusted estimates and, if applicable, confounder-adjusted estimates and their precision (e.g., 95% confidence interval). Make clear which confounders were adjusted for and why they were included<br>(b) Report category boundaries when continuous variables were categorized<br>(c) If relevant, consider translating estimates of relative risk into absolute risk for a meaningful time period | (a) Results: Dataset characteristics; Forecasting model performance; Tables 1 and 2<br>(b) Not applicable<br>(c) Not applicable |  |  |
| Other analyses | 17 | Report other analyses done—e.g., analyses of subgroups and interactions, and sensitivity analyses | Results: Comparison with a composite total-volume benchmark; Stability of model rankings; Supplementary Results |  |  |
| **Discussion** |  |  |  |  |  |
| Key results | 18 | Summarise key results with reference to study objectives | Discussion, paragraph 1 |  |  |
| Limitations | 19 | Discuss limitations of the study, taking into account sources of potential bias or imprecision. Discuss both direction and magnitude of any potential bias | Discussion, paragraph 6 | RECORD 19.1: Discuss the implications of using data that were not created or collected to answer the specific research question(s). Include discussion of misclassification bias, unmeasured confounding, missing data, and changing eligibility over time, as they pertain to the study being reported. | RECORD 19.1: Discussion, paragraph 6 |
| Interpretation | 20 | Give a cautious overall interpretation of results considering objectives, limitations, multiplicity of analyses, results from similar studies, and other relevant evidence | Discussion |  |  |
| Generalisability | 21 | Discuss the generalisability (external validity) of the study results | Discussion, paragraph 6 |  |  |
| **Other Information** |  |  |  |  |  |
| Funding | 22 | Give the source of funding and the role of the funders for the present study and, if applicable, for the original study on which the present article is based | Acknowledgements; Methods: Role of the funding source |  |  |
| Accessibility of protocol, raw data, and programming code |  | .. |  | RECORD 22.1: Authors should provide information on how to access any supplemental information such as the study protocol, raw data, or programming code. | RECORD 22.1: Data sharing |

\*Reference: Benchimol EI, Smeeth L, Guttmann A, Harron K, Moher D, Petersen I, Sørensen HT, von Elm E, Langan SM, the RECORD Working Committee.  The REporting of studies Conducted using Observational Routinely-collected health Data (RECORD) Statement.  *PLoS Medicine* 2015; in press.
\*Checklist is protected under Creative Commons Attribution (CC BY) license.

